# Insulin resistance and glycemic burden exhibit distinct perturbation patterns in the immune-metabolic axes of the diabetic landscape

**DOI:** 10.64898/2026.12.16.26370628

**Authors:** Deepshikha Singh, Madhumati Vaishnav, Hussain Beig, Amit Singh, Sathyanarayana Srikanta, Nagasuma Chandra

## Abstract

**Background:** Glycemic burden (GB) and insulin resistance (IR) are interconnected but biologically distinct dimensions of type 2 diabetes. Their distinct patterns of immune and metabolic perturbation, as well as their modifiability, are poorly characterized.

**Methods:** We developed a deeply phenotyped South Asian Metabolic and Diabetic cohort, SAMDiab, and cross-validated our observations in 2 large external cohorts, Arivale (n = 764) and MetaCardis (n = 1052). Using clinical, blood count, and whole-blood transcriptome data, we separated the immune and metabolic programs of IR from those associated with GB using mutually adjusted continuous measures and network-based modeling. Additionally, the modifiability of the resulting signatures was assessed longitudinally in Arivale (n=684) during a healthy-lifestyle intervention.

**Findings:** After mutual adjustment with each axis, IR was positively associated with neutrophil count, C-reactive protein, and uric acid, and GB with eosinophil count, ketone bodies, and apolipoprotein B/A1 ratio. Consistent with the clinical observations, transcriptomic programs followed a similar split. IR was linked to neutrophil-centered programs: increased granulopoiesis, neutrophil degranulation, and stress-signaling pathways. GB was linked to eosinophil-associated and leukocyte-trafficking programs. Metabolic network analysis showed that the two axes also have distinct metabolic programs. IR was characterized by glucose transport, glycogen breakdown, glutathione turnover, and NAD metabolism, whereas GB was characterized by lipid mobilization, mitochondrial fatty acid oxidation, and bile acid metabolism. Both axes shared altered glycolysis and branched-chain amino acid metabolism, but via different transcriptional routes. Each axis’s molecular programs best classified its own clinical state, and clinical, plasma proteomic, and metabolomic data from Arivale and MetaCardis supported these associations. With lifestyle intervention, HbA1c responded more than HOMA-IR, and the associated metabolic programs responded heterogeneously.

**Interpretation:** GB and IR are distinct, complementary axes of metabolic dysfunction with separable immune and metabolic signatures that explain heterogeneity beyond conventional glycemic status. The expression of neutrophil-centered programs scaled with IR severity, independent of glycemic burden, whereas eosinophil- and leukocyte-trafficking programs scaled with GB, independent of IR severity. The observed neutrophil programs may connect IR to neutrophil-mediated vascular and renal complications in diabetes. Finally, heterogeneous responses of metabolic programs to lifestyle intervention support the need for mechanism-informed treatment strategies.

**Funding:** Indian Institute of Science Digital Health Initiative; Indian Council of Medical Research and Department of Biotechnology, Government of India.

## Introduction

Across the (pre)diabetic spectrum, hyperglycemia and insulin resistance (IR) represent two closely interconnected but biologically distinct pillars of metabolic dysfunction. The traditional view of type 2 diabetes (T2D) as a relatively homogeneous disorder managed through a stepwise, ‘one-size-fits-all’ approach to glycemic control is increasingly being revised^1^. Extensive clinical, genetic, and molecular evidence demonstrates that T2D is a heterogeneous syndrome arising from multiple biological processes converging on dysregulated glucose homeostasis as a traceable marker^2–4^. A conceptual foundation for precision diabetology has emerged from data-driven clustering studies across diverse cohorts that have delineated several metabolic phenotypes in T2D, providing a path forward for disease characterization and for therapeutic strategies informed by the underlying pathophysiology^2,5^. Yet, despite this growing recognition of heterogeneity, clinical management remains predominantly glucose-centric, with considerably less cognizance of the biological consequences of insulin resistance itself^6^.

Insulin resistance can precede overt hyperglycemia and is a major determinant of metabolic disease progression^7,8^. It arises from complex interactions among metabolic tissues, involving alterations in insulin signaling, substrate utilization, mitochondrial and cellular metabolism, and intercellular communication. Because insulin signaling is fundamental to the regulation of metabolism across multiple tissues^8^, perturbation of this pathway affects far more than glucose and lipid homeostasis, influencing broader cellular functions^9^.

Chronic, low-grade inflammation is an established feature of T2D and a driver of its metabolic and vascular complications. Clinical studies in otherwise healthy individuals have demonstrated that hyperglycemia and hyperinsulinemia can exert divergent effects on inflammatory and thrombotic responses, suggesting that these metabolic features may have separable biological consequences^10,11^. Beyond these observations, a comprehensive characterization of the molecular and cellular programs associated with insulin resistance (IR) and hyperglycemia (GB) across the (pre)diabetic landscape is lacking. This distinction becomes particularly relevant given the differential complication profiles associated with established diabetes subtypes. In the ANDIS classification, severe insulin-deficient diabetes (SIDD), characterized by pronounced hyperglycemia and impaired insulin secretion, has been associated with a higher burden of retinopathy and other microvascular complications^2^. In contrast, severe insulin-resistant diabetes (SIRD), characterized by marked insulin resistance, has been observed to have a prevalent occurrence of cardiovascular and renal complications^12^. These observations suggest that distinct metabolic axes may drive partially divergent biological programs and clinical outcomes, yet the molecular basis of this heterogeneity remains poorly understood.

Although skeletal muscle, liver, and adipose tissue are established sites of insulin resistance, growing evidence suggests that circulating immune cells may both respond to and contribute to systemic metabolic dysfunction^13,14^. Determining whether immune-cell dysfunction is associated with IR independently of overt hyperglycemia could help distinguish the biological consequences of insulin resistance from those more directly related to elevated glucose. Several multi-omic clinical studies have examined the various pillars of metabolic syndrome and their associated heterogeneity. A recent study demonstrated that several proteomic and phosphoproteomic shifts in skeletal muscle tissue in both normoglycemic and T2D states were directly and more strongly associated with insulin resistance^15,16^. In another study examining the heterogeneity of diabetes, the group identified immune cell-based endotypes, with the most severe endotype associated with increased neutrophil and monocyte counts^17^. As blood is readily accessible in clinical care, many studies have focused on developing a multi-omic signature panel to characterize patient heterogeneity across multiple axes of metabolic syndrome^18–21^. These signatures provide insights into disease classification and take one step further toward the central challenge of prognosis: predicting an individual patient’s trajectory, with a broad goal of identifying individuals at risk of developing cardiovascular, renal, neurological, and other complications. However, despite their potential, clustering-based approaches can yield varied patient subgroupings depending on the input variables, analytical strategies, and population composition^22^. Additionally, clustering membership alone may not completely capture the underlying biological processes driving disease heterogeneity. A complementary approach is to investigate the molecular contributions of individual clinical axes, thereby identifying the biological perturbations associated with each axis independently of broader cluster assignments. Such an understanding would provide a mechanistic basis for interpreting the heterogeneity observed across patient subgroups and help establish how individual metabolic disturbances contribute to the emergence of distinct disease phenotypes.

Towards this goal, we investigate whether IR and GB are associated with distinct molecular programs by identifying mechanism-based, multi-omic metabolic and immune signatures across the diabetic landscape. We use complementary measures of insulin resistance and glycemic burden to define metabolic states and integrate clinical phenotypes and measurements of circulating immune cells with whole-blood transcriptomic profiles. We then employ network-modeling approaches to identify biologically relevant metabolic, cellular, and immune signaling programs. We next examine how these molecular and cellular signatures respond to a healthy lifestyle intervention to determine whether programs associated with insulin resistance and glycemia exhibit differential modifiability. Taken together, our framework provides a multidimensional characterization of metabolic heterogeneity. It has led to the identification of molecular patterns that distinguish insulin resistance from those more closely related to glycemic dysregulation, as well as the extent to which they are modifiable following metabolic intervention.

## Results

### Comprehensive clinical laboratory profiling indicates Insulin Resistance and Glycemic Burden form two distinct axes of the Diabetes landscape

To study the orthogonal framework of diabetes, comprising IR and GB, we first created a deeply phenotyped discovery cohort (SAMDiab) spanning the glycemic spectrum and used data from the Arivale and Metacardis cohorts for validation (Figure 1a). We collected blood samples after 12 hours of fasting and performed a comprehensive set of ∼50 clinical laboratory tests to assess diabetes, along with anthropometric measurements and a whole-blood transcriptome from the same blood draw. To quantify GB and IR, we used HbA1c as an established marker of long-term glycemic burden and HOMA2-IR as a proxy estimate of insulin resistance. This study design allowed us to directly associate changes linked to GB or IR while adjusting for the other. As our initial dataset, SAMDiab comprised 54 treatment-naive individuals of South Asian ethnicity (30 women, 24 men, aged 16–78, body mass indices (BMIs) ranging from 16.5 to 55 kg/m²) sampled in the fasting state across the normoglycemic, prediabetic, and diabetic spectrum with HbA1c ranging from 4.5 to 14.5 (Figures 1b and 1c).

**Figure 1:**
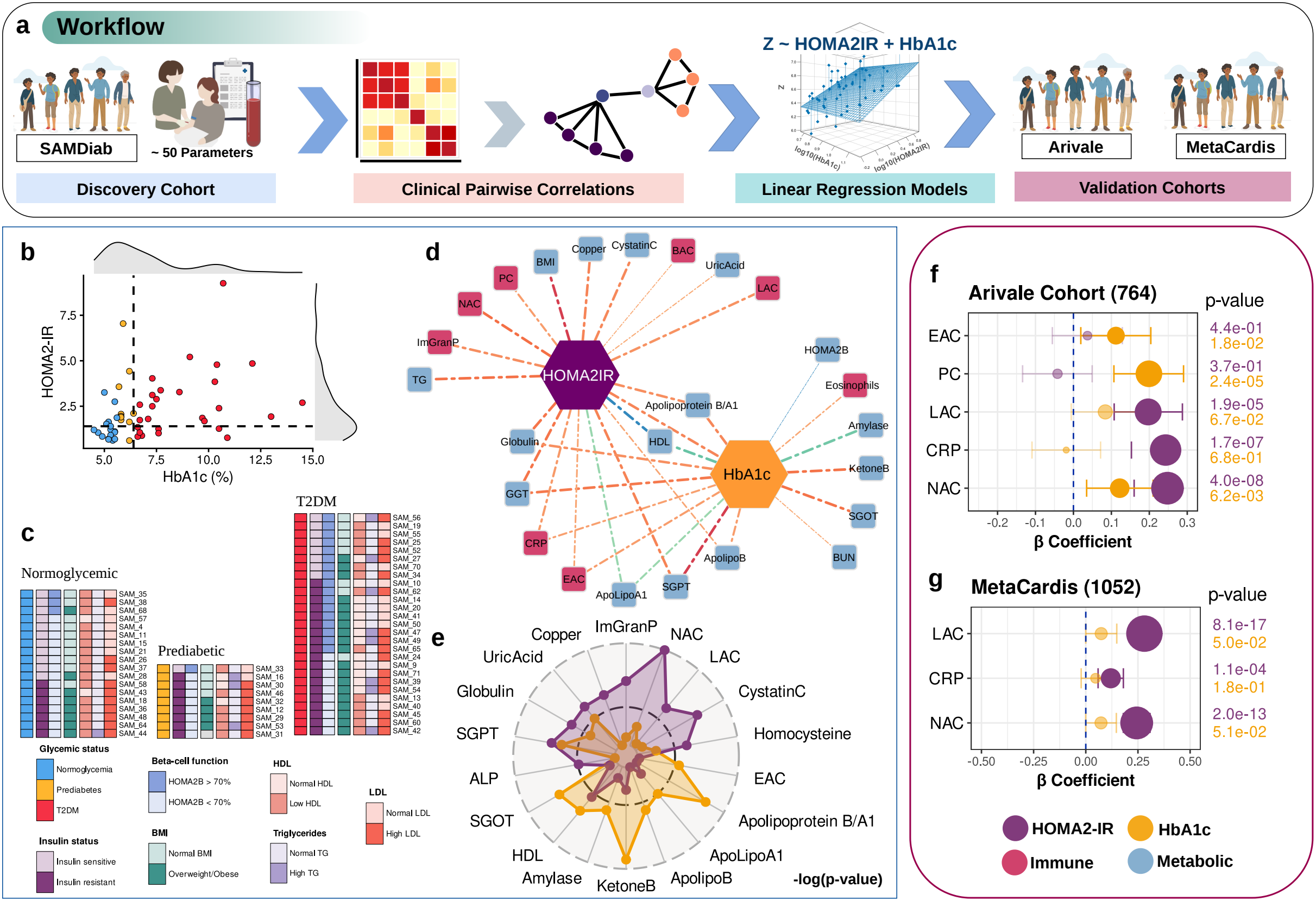
A dual-axis framework to characterize the clinical and molecular heterogeneity of type 2 diabetes using insulin resistance and glycemic burden. **(a)** Overview of the analytical workflow. The SAMDiab cohort served as the discovery cohort, comprising individuals with normoglycemia, prediabetes, and T2D. Approximately 50 clinical and biochemical parameters were assessed to characterize metabolic heterogeneity across IR and GB axes. Clinical pairwise correlations and network-based analyses were used to identify relationships among clinical parameters, followed by linear regression modeling to distinguish associations with insulin resistance (HOMA2-IR) and glycemic burden (HbA1c). Findings were subsequently evaluated in two independent cross-sectional cohorts, Arivale and MetaCardis. **(b)** Clinical and metabolic profiles of individuals in the SAMDiab cohort, stratified by glycemic status (normoglycemic, prediabetic, and T2D). **(c)** The heatmap represents the distribution of clinical parameters across individuals, including insulin resistance, beta-cell function, BMI, HDL, LDL, and triglycerides. **(d)** Clinical association network illustrating the relationships of individual clinical parameters with HOMA2-IR and HbA1c. Nodes represent the two metabolic axes and associated clinical parameters, with colors distinguishing immune-related and metabolic parameters. Edge colors indicate associations with the respective axes. Immune-related and metabolic parameters are distinguished by pink and blue colors, respectively, in the clinical association network. **(e)** Radar plot depicting the relative clinical association profiles of HOMA2-IR and HbA1c across selected clinical parameters, highlighting their distinct and partially overlapping patterns of association using -log_10_(p-value). (f-g) Validation of clinical associations in the independent **(f)** Arivale (n = 764) and **(g)** MetaCardis (n = 1,052) cohorts. Forest plots show regression coefficients **(β)** and corresponding p-values for immune parameters modeled against HOMA2-IR (purple) and HbA1c (orange). Point size represents the strength of statistical significance, and horizontal bars indicate the corresponding confidence intervals. Icons adapted from Bioicons.

To examine whether the IR and GB axes represent distinct pathophysiological states, we screened for any significant associations with the clinical, cellular, and biochemical parameters in the SAMDiab cohort. Instead of treating IR and GB as categorical labels, we treated them as continuous biological axes and identified parameters whose abundance varies progressively with each. For this, we performed pairwise Pearson correlations for each parameter to identify those associated with either HOMA2-IR or HbA1c. After adjusting for FDR < 0.01, we constructed an interaction network showing parameters uniquely associated with IR, GB, or both (Figure 1d). The neutrophil absolute count (NAC) and C-reactive protein (CRP) levels were positively correlated with IR, whereas the eosinophil absolute count (EAC) was positively associated with GB. Across metabolic clinical markers, correlations were observed for serum urate, Cystatin C, and Copper levels with IR, and ketone bodies, amylase, Apolipoprotein B/A1 ratio, and liver function markers such as SGOT and SGPT with GB. Further, to probe the divergence in the immune and metabolic programs along the IR and GB axes, we fit linear regression models for each IR- and GB-associated parameter, adjusting for the independent contributions of IR and GB: Parameter ∼ HOMA2-IR + HbA1c. This approach allowed us to assess the association of each parameter with HOMA2-IR while accounting for HbA1c, and vice versa, thereby distinguishing features associated with insulin resistance from those independently associated with glycemic status. Similar to the patterns observed in the correlation network, several clinical features were independently associated with each of these metabolic axes. Interestingly, the positive associations of parameters such as Neutrophil Absolute Counts (β = 0.39, p-value = 0.0002), Lymphocyte Absolute Counts (β = 0.127, p-value = 0.014), and uric acid (β = 0.295, p-value = 0.01) with IR were consistent. On the other hand, Eosinophil Absolute Counts (β = 0.023, p-value = 0.029), Apolipoprotein B/A1 (β = 0.041, p-value = 0.0012), and ketone bodies (β = 0.514, p-value < 0.0005) were independent associates along the GB axis (Figure 1e).

Intrigued by the divergence of the immune cell parameters, we wanted to test whether these associations with the IR and GB axes are generalizable and hold across other ethnicities. For this, we leveraged the large-scale, deeply phenotyped Arivale and MetaCardis cohorts and performed the analyses independently within each cohort. The cross-sectional Arivale cohort comprised 764 individuals spanning the metabolic syndrome spectrum, while the MetaCardis, a diabetes-centric cohort, comprised 1052 individuals. The findings from the SAMDiab cohort were evaluated in both cohorts, confirming the strong associations of NAC, LAC, and CRP with IR and EAC with GB (Figure 1f and 1g). Additionally, a positive association was observed for platelet counts with GB in the Arivale cohort (Figure 1f). Altogether, the differences in associations between IR and GB suggest distinct hematological, immune, and metabolic patterns of perturbation across the diabetic landscape.

### Network models integrating whole-blood transcriptomes indicate distinct patterns of perturbation along the IR and GB axes

Next, to investigate whether the distinction in associations between clinical and biochemical parameters and the IR and GB axes is also reflected in molecular perturbations, we obtained bulk transcriptomes from circulating blood cells in the SAMDiab cohort. To identify axis-specific molecular perturbation patterns, we first performed correlation analysis for each gene with respect to both axes (Figure 2a, Workflow). This clearly indicated distinct gene panels whose expression values significantly correlated (p-value < 0.05) (Figure 2b) with either the IR or the GB axes, with minimal overlap between them (Figure 2c).

**Figure 2.**
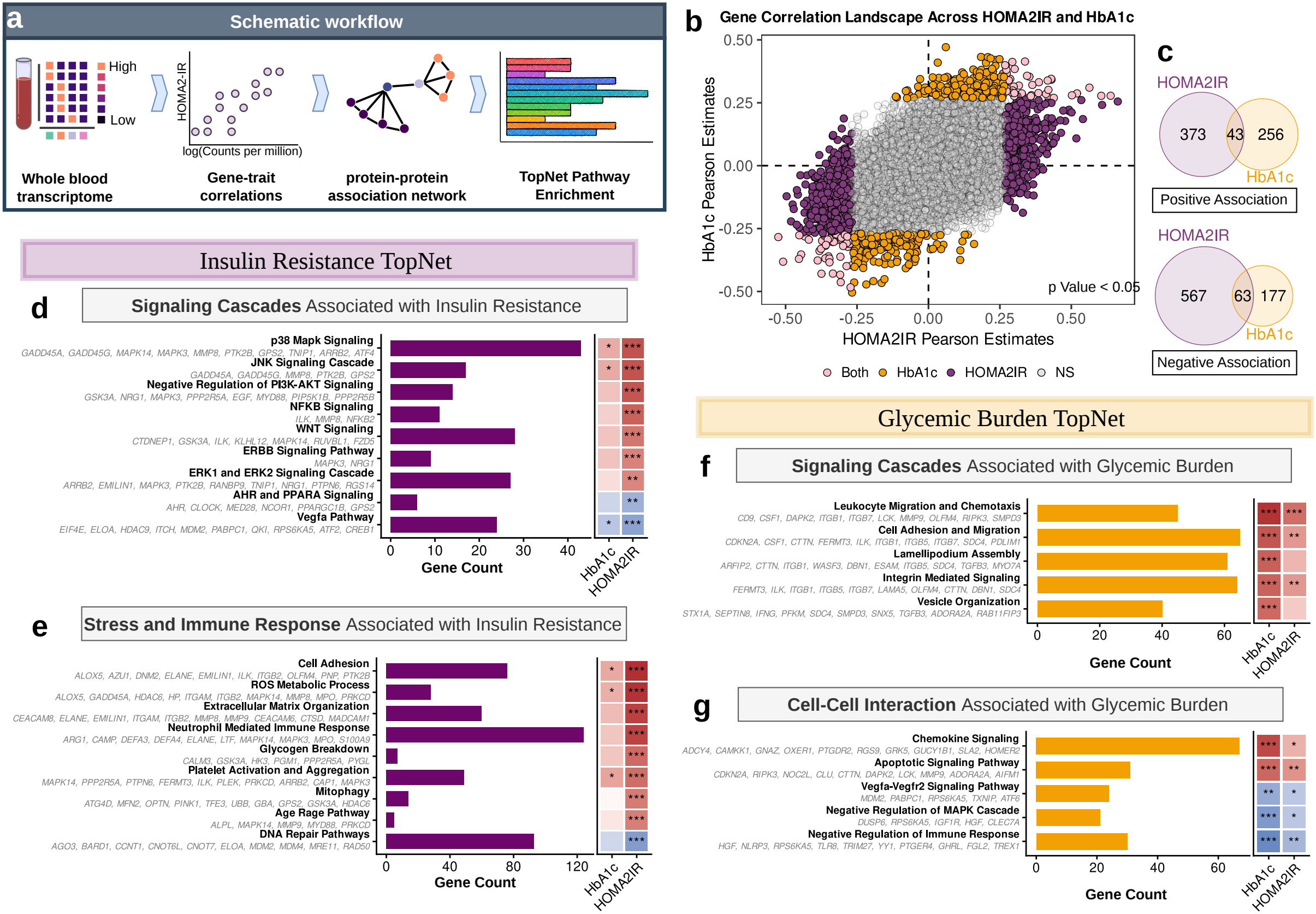
Network models of whole-blood transcriptomes show distinct perturbation patterns along the insulin resistance (IR) and glycemic burden (GB) axes. **(a)** Schematic of the workflow. Whole-blood transcriptomes were correlated gene by gene with each axis. The correlation estimates were overlaid on a protein–protein association network to extract the most perturbed subnetworks (TopNets). Pathway enrichment was then run on each TopNet. **(b)** Gene–trait correlation landscape. Each point represents a gene, plotted against its Pearson correlation with HOMA2-IR (x-axis) and HbA1c (y-axis). Purple points are significant (p < 0.05) for HOMA2-IR only, gold for HbA1c only, and pink for both. Grey points are not significant (NS). Dashed lines mark zero correlation. **(c)** Venn diagrams of genes significantly associated with HOMA2-IR (purple) and HbA1c (gold). The upper diagram shows positive associations (373 HOMA2-IR-specific, 43 shared, 256 HbA1c-specific). The lower diagram shows negative associations. (d,e) Functional enrichment of the IR TopNet. Panel d shows signaling cascades, and panel e shows stress- and immune-response programs. Bars show the number of TopNet genes in each pathway. Representative genes are listed under each pathway name. The heatmaps on the right give the direction and strength of each pathway’s association with HbA1c and HOMA2-IR (red, positive; blue, negative). Asterisks denote significance(*, p < 0.05; **, p < 0.005; ***, p < 0.0001). (f,g) Functional enrichment of the GB TopNet. Panel f shows signaling cascades, and panel g shows cell–cell interaction programs. Icons adapted from Bioicons.

To identify the most influential genes associated with either axis and to obtain mechanistic insights into the underlying cascades of biological perturbations, we adapted a network-mining framework, broadly similar to PathExt^23^. Overlaying the gene-wise Pearson correlation estimates along each axis onto a curated knowledge-based protein–protein interaction network, Decagon^24^, we computed subnetworks representing IR and GB network models with the highest perturbations (referred to as TopNets hereafter).

Functional enrichment analysis of the TopNets indicated that pathways associated with innate immune activation, signaling cascades involved in cellular stress, and stress adaptation were predominant in IR (Figure 2d). These included pathways such as p38 MAPK Signaling (MAPK14, GADD45A, GADD45B, etc.; q-value < 0.0001), components of ERK Signaling (q-value = 3.3 × 10-7) and ERBB signaling (MAPK3, NRG1, ARRB2; q-value < 0.002, GOBP), NF-κB signaling (NFKB2, ILK; q-value = 3.6 × 10^−6^), as well as key components of the Protein Kinase C (PKC) pathway (PRKCD, PTK2B, PLEK). In parallel, cellular homeostasis pathways exhibited altered regulation, including PI3K-AKT signaling (q-value = 0.005); the WNT pathway (Negative regulators and components of WNT Signaling: GSK3A, CTDNEP1, FZD5; q-value = 0.002); and AHR (GOBP Circadian Rhythm: AHR, CLOCK; q-value = 3.5 × 10^−7^) and PPAR mediators (PPARGC1B), with perturbations affecting pathway components and regulatory mediators.

The system’s profile of a stress-adaptive immune response was evident by the enrichment of mitophagy and autophagy pathways (PINK1, OPTN, ATG4D, MFN2, TFE3, etc.; q-value = 0.005 and q-value = 0.001, respectively) mRNA stability and stress regulation (EIF4E, ITCH, MDM2, PABPC1, QKI, RPS6KA5; q-value = 4.3 × 10^−7^), cell adhesion (EMILIN1, ILK, ITGB2, PTK2B, etc.; q-value = 2.7 × 10^−13^). Additionally, immune-associated enrichment profiles included Matrix reorganization (ELANE, ITGAM, MMP8, MMP9, CEACAM6, MADCAM1, etc.; q-value = 4.6 × 10^−9^), platelet aggregation (FERMT3; q-value = 1.09 × 10^−5^), and neutrophil-mediated immune response (ELANE, CAMP, DEFA3, DEFA4, LTF, MPO, S100A9, etc.; q-value = 3.8 ×10^−36^). Metabolic processes such as glycogen breakdown (CALM3, GSK3A, PGM1, PYGL, PPP2R5A; q-value = 9.96 × 10^−5^) and ROS metabolism (MAPK14, NCF4, NCF2, MPO, etc.; q-value < 0.005), along with significant downregulation of DNA repair pathways (MDM2, RAD50, AGO3, BARD1, CCNT1, etc.; q-value = 0.001) were also noted along the IR axis. (Figure 2e)

In parallel, the GB-associated TopNet was predominantly characterized by perturbations in cellular organization and immune-cell communication, with enrichment of signaling cascades such as Chemokine signaling (q-value < 9 × 10^−8^) and apoptotic signaling (q-value < 0.0005), and by downregulation of inhibitors of the MAPK cascade and activators of the PI3K-AKT pathway (DUSP6, IGF1R, HGF, CLEC7A; q-value < 0.0005) (Figure 2f). In parallel, several pathways governing leukocyte migration and chemotaxis, integrin-mediated adhesion, cellular reorganization, Lamellipodium assembly, and vesicular organization were also enriched along the GB axis (Figure 2g). Independently, a regulator of platelet aggregation, Thrombomodulin (THBD), was downregulated with GB (R = -0.48, P < 0.0005), while other key components of platelet activation were upregulated along the GB axis (q-value < 2 × 10^−22^). Together, these changes indicate that GB is associated with transcriptional remodeling of immune-cell trafficking, adhesion, activation, and intercellular communication.

### IR- and GB-associated molecular programs form distinct, axis-specific pathway signatures

Next, to determine whether the two disease axes captured genuinely distinct biological states, we sought to identify pathway-level signatures associated with each axis. We trained Random Forest models using pathway scores from each TopNet consisting of 19 IR and 9 GB molecular programs to classify the corresponding clinical metabolic states: IR vs IS for the IR Programs (Figure 3b) and HG vs NG for the GB Programs (Figure 3c). The IR-associated pathway signature showed its strongest classification performance for insulin resistance (AUC ROC: 0.94) (Figure 3d), whereas the GB-associated pathway signature preferentially discriminated glycemic states (AUC ROC: 0.85) (Figure 3e). To test how specific the signatures were to their clinical axes, we performed cross-classification and found much lower AUCs than for their own axes, thus demonstrating axis-specificity (Figure 3d, 3f). Further, to test whether any of the other clinical parameters were confounders, we evaluated the classification with respect to BMI, TG, LDL, HOMA2B, and HDL. We observed that none of them exhibited a high AUC, further emphasizing the IR and GB-axis specificity. Next, to identify pathways with the highest classification power individually, we assessed pathway feature-level associations using McFadden’s pseudo-R2 from logistic regression models. Among IR-associated molecular programs, the ROS metabolic process, cellular adhesion, and neutrophil-mediated immune response showed the strongest discriminatory performance. In contrast, vesicle organization, leukocyte migration, and chemotaxis were among the prominent GB-associated molecular programs distinguishing hyperglycemia from normoglycemia (Supplementary Figure S1). As expected, stronger associations were noted between IR-associated molecular programs and HOMA2-IR, and between GB-associated molecular programs and HbA1c, relative to other metabolic parameters (Supplementary Figure S1). Consistent with the pathway-level findings, gene-level analysis of these programs identified distinct top genes for each axis (e.g., LCN2, MMP8 and LTF for IR; COLGALT2, FGL2 and HGF for GB), which correlated most strongly with HOMA2-IR and HbA1c, respectively (Supplementary Figure S1 b,c,e, and f). Collectively, these findings suggest that rather than a generalized signature of metabolic dysfunction, the IR- and GB-associated TopNets capture axis-specific molecular rewiring.

**Figure 3:**
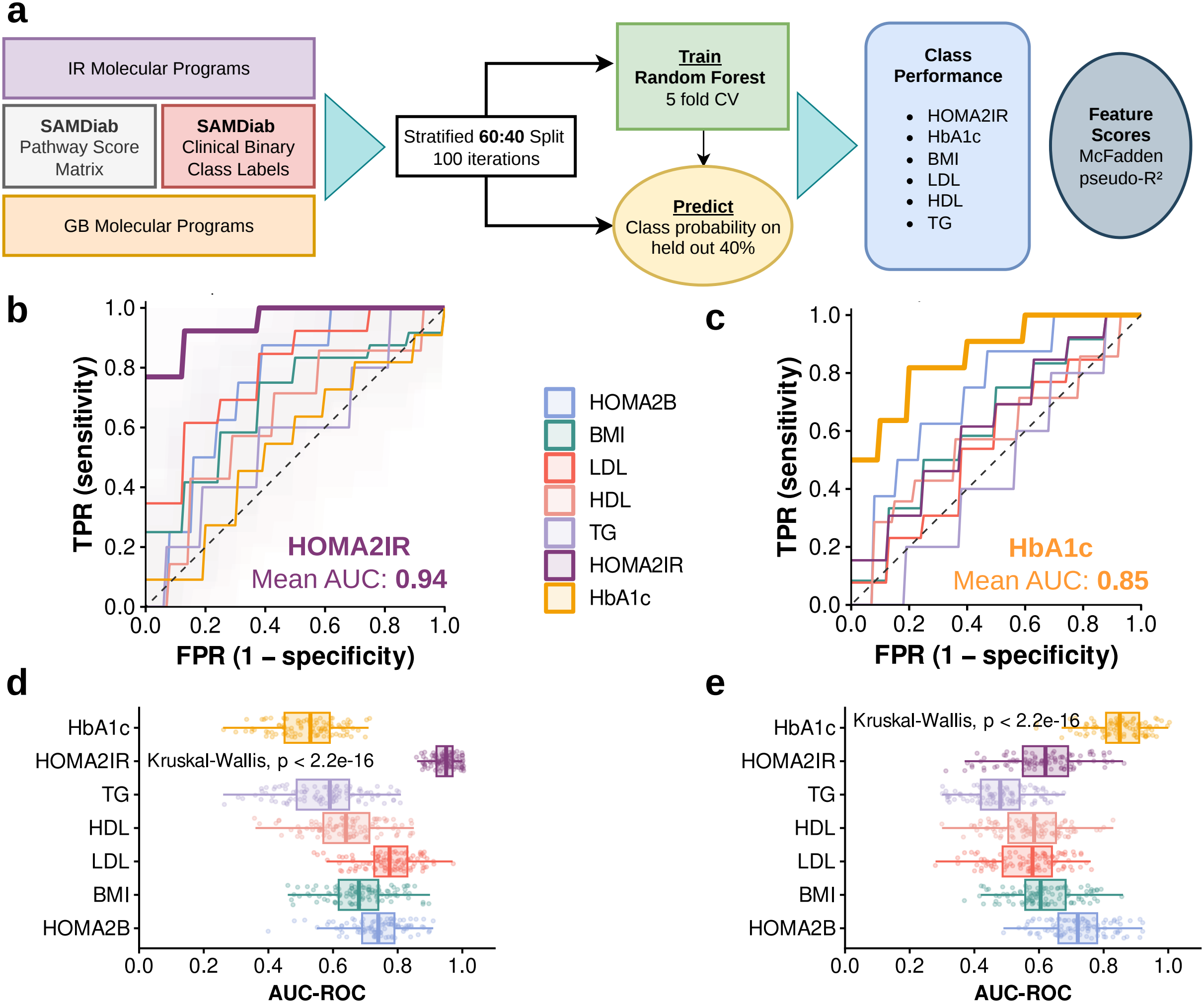
IR (left) and GB (right) programs are specific to their clinical status rather than other phenotypes. **(a)** Schematic overview of the classification workflow using transcriptomic molecular programs linearly associated with the IR and GB axes as input features to predict individual clinical states. (b,d) Receiver operating characteristic (ROC) curves showing the classification performance of the molecular programs across seven clinical parameters: HOMA2-IR, HbA1c, HOMA2-B, BMI, LDL, HDL, and triglycerides (TG). Classification performance of the HOMA2-IR (left) and HbA1c (right) TopNet pathway signatures across clinical parameters. **(b)** The IR signature performed best for HOMA2-IR (median AUC = 0.94), and **(c)** the GB signature for HbA1c (median AUC = 0.85). **(d,e)** Distribution of AUC-ROC values across repeated classification runs for each clinical parameter, represented as boxplots with individual data points. The boxplots summarize the median and interquartile range of the classification performance. Differences in AUC-ROC distributions across clinical parameters were assessed using the Kruskal–Wallis test. The mean AUC-ROC for HOMA2-IR in panel **(b)** is indicated.

### IR and GB exhibit distinct myeloid cellular and molecular landscapes

To determine the source of the distinct signaling programs identified by the TopNet analyses in the immune cell population, we integrated complete blood count (CBC)-derived immune cell profiles with whole-blood transcriptomic data. Using Pearson correlation, we evaluated the association between all significant TopNet genes and the six major circulating immune cell populations (Figure 4a). The computed correlation estimates for all gene-immune cell pairs showed that the IR TopNet genes exhibit the strongest positive correlations with neutrophil counts (NAC), followed by immature granulocytes (ImGran) (Kruskal–Wallis, *P* < 2.2 × 10^−16^). Using an association network constructed from only significant gene–immune cell correlations of the top IR genes yielded a dense, neutrophil-centered network that interacted with immature granulocytes (Figure 4b). Markers of specific (secondary) granules, including LCN2, LTF, CAMP, MMP8, OLFM4, CEACAM6, CEACAM8, HP, and TCN1, exhibited strong positive associations with both neutrophil counts (NAC) and immature granulocytes, suggesting enhanced neutrophil activation and granulopoiesis (Figure 4c). In contrast, primary granule components, including ELANE, AZU1, DEFA3, DEFA4, and RNASE3, were preferentially associated with immature granulocytes, reflecting early stages of neutrophil maturation linked with IR.

**Figure 4.**
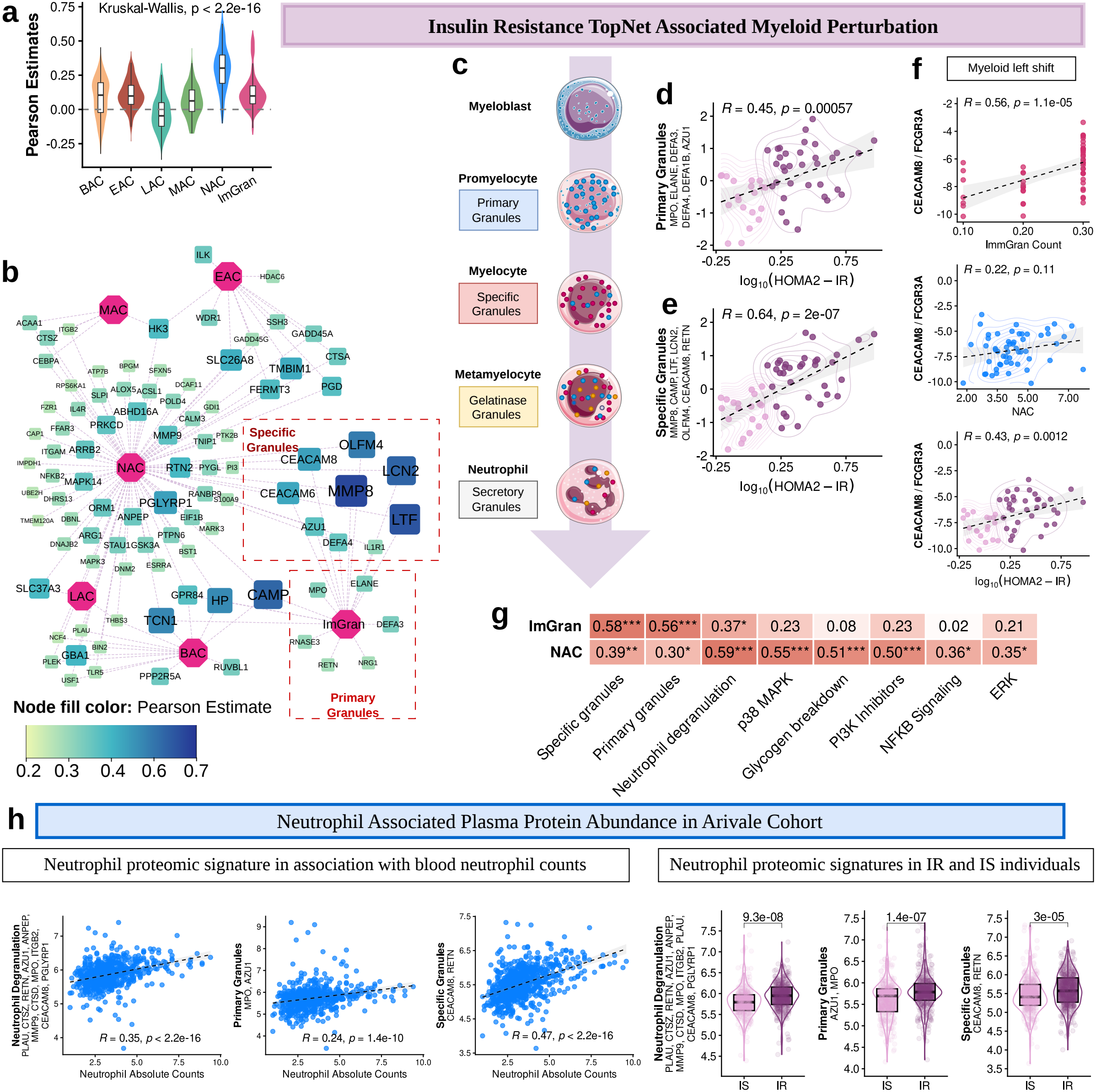
Distinct immune-cell transcriptional programs associated with insulin resistance and glycemic burden reveal divergent myeloid and granulocyte-associated perturbations. **(a)** Distribution of Pearson correlation estimates across different immune-cell populations, including basophils (BAC), eosinophils (EAC), lymphocytes (LAC), monocytes (MAC), neutrophils (NAC), and immature granulocytes (ImGran). Violin plots depict the distribution of association estimates, with significant differences across cell populations assessed using the Kruskal–Wallis test. **(b)** IR-associated TopNet highlighting the molecular interactions and gene expression signatures associated with myeloid perturbations. Node fill color represents the Pearson correlation estimate. The network highlights the association between neutrophil activation and granule-associated proteins, including specific and primary granule components, and the IR-associated molecular landscape. (c–e) Associations between the IR axis (log₁₀ HOMA2-IR) and the expression signatures of specific granule **(d)** and primary granule **(e)** proteins. Scatter plots show the relationship between HOMA2-IR and the respective granule-associated molecular signatures, with correlation coefficients **(R)** and corresponding P-values indicated. **(f)** Association of the myeloid left-shift signature with immature granulocyte abundance and neutrophil activation, assessed using CEACAM8/FCGR3A expression ratios in relation to immature granulocyte counts and neutrophil absolute counts (NAC). **(g)** Correlation matrix illustrating the relationships between immature granulocyte and neutrophil absolute counts and selected molecular programs. Values represent correlation coefficients, with asterisks indicating statistical significance. **(h)** Validation of neutrophil-associated plasma protein signatures in the independent Arivale cohort. The left panel shows associations between neutrophil absolute counts and the plasma abundance of proteins associated with neutrophil degranulation, primary granules, and specific granules. The right panel compares the abundance of these protein signatures between insulin-sensitive (IS) and insulin-resistant (IR) individuals. Correlation coefficients and corresponding P-values are indicated for the association analyses, while P-values for group comparisons are shown above the respective distributions. Icons adapted from Bioicons.

Given the association of the IR TopNet genes with the interlinked NAC and immature granulocytes, we next checked whether an increased left shift in granulopoiesis accompanies IR. To this end, we examined the transcriptional signatures of stage-specific granule formation (Figure 4c). Composite primary (azurophilic, Figure 4d) and specific (secondary) granule signatures (Figure 4e) both increased significantly with HOMA2-IR (*R* = 0.64, *P* = 2 × 10^−7^, *R* = 0.45, *P* = 5.7 × 10^−4^, respectively). Since IR is associated with the granular abundance of primary and specific granules in immature granulocytes and NAC, we next wanted to check whether this was reflected in the myeloid landscape shift at the cellular level. For this, we examined the CEACAM8/FCGR3A (CD66b/CD16) expression ratio, a marker acquired during neutrophil development and a recognized indicator of the abundance of immature-to-mature granulocytes. The ratio showed a significant association with immature granulocyte counts (*R* = 0.56, *P* = 1.1 × 10^−6^). The upward trend in CEACAM8/FCGR3A in immature granulocytes was also shown to be significantly associated with insulin resistance (*R* = 0.43, *P* = 0.0012) (Figure 4f).

After establishing that IR was linked to the myeloid landscape shift at the granulocytic level, we next examined whether IR was associated with the molecular perturbations at the cellular phenotypic level. The granular gene sets, such as primary and specific granules, were more directly associated with immature granulocytes than NAC. At the phenotypic level, pathways that were relevant in neutrophil effector function and linked with IR, such as neutrophil degranulation, glycogen breakdown, and p38 and ERK signaling, were directly linked to perturbations in Neutrophil Absolute counts (Figure 4g). Collectively, these perturbations suggested that IR-linked molecular programs are associated with both increased granulopoiesis and activation of mature neutrophils.

Next, to validate the physiological implications of this shift in granulopoiesis and neutrophil activation in the blood plasma, we examined the proteomic abundance of genes enriched in Neutrophil degranulation, primary granules, and specific granules from the cross-sectional Arivale cohort (Figure 4h). Primary and specific granule proteins, along with Neutrophil degranulation proteins associated with inflammation and coronary vascular disease, were shown to correlate significantly with the neutrophil absolute counts (Figure 4h, left). Similar to the association between NAC and IR, these proteins were also differentially abundant in insulin-resistant compared with insulin-sensitive individuals, consistent with our observations from SAMDiab (Figure 4h, right).

Along the GB axis, the associated TopNets were predominantly organized around eosinophils, with genes involved in immune activation, cell adhesion, migration, and vesicular trafficking showing preferential associations with eosinophil abundance (Figure 5a). Further, eosinophil marker expression, including genes identified via Human Protein Atlas^25,26^, closely tracked eosinophil abundance (*R* = 0.79, *P* = 1 × 10^−12^, Figure 5b) and increased with HbA1c (*R* = 0.36, *P* = 0.0077) (Figure 5c), reinforcing that glycemic burden is associated with a distinct eosinophil-centered immune program.

**Figure 5:**
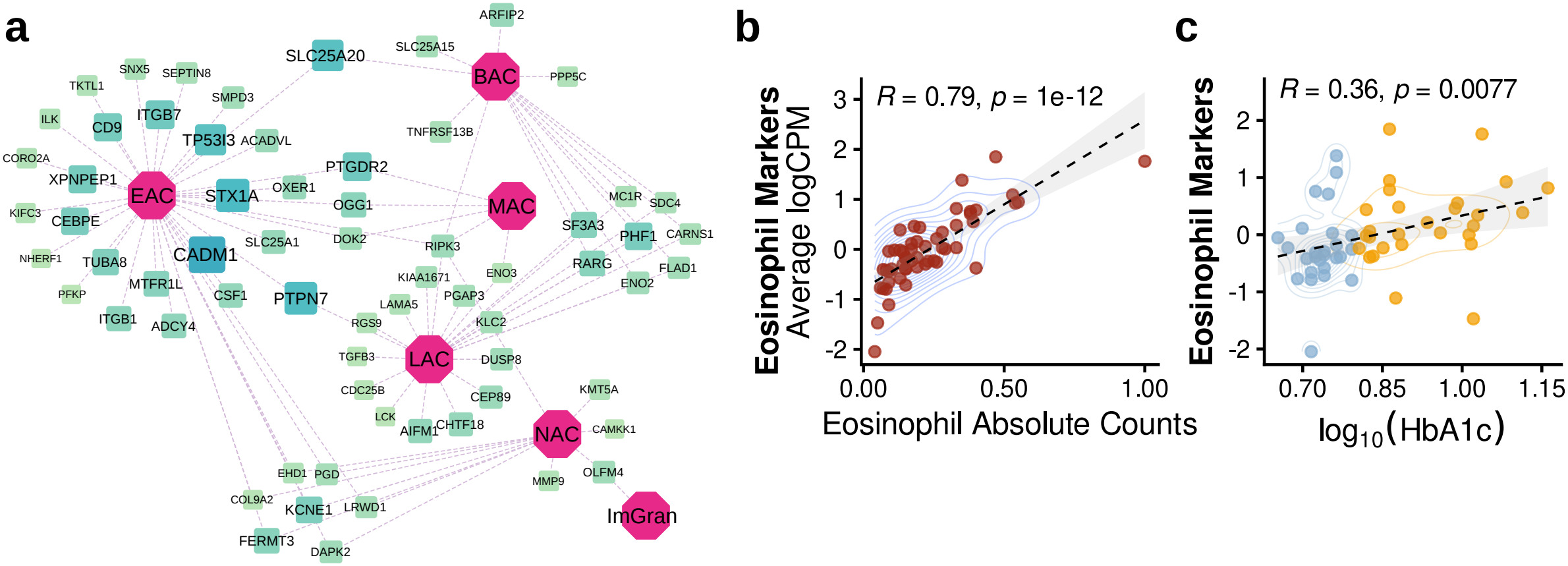
GB-associated TopNet is linked with eosinophilic molecular program. **(a)** GB-associated TopNet depicting the molecular interactions and transcriptional perturbations associated with myeloid and immune-cell processes. **(b)** Associations of eosinophil-associated molecular markers with eosinophil absolute counts and **(c)** glycemic burden (log₁₀ HbA1c). Correlation coefficients **(R)** and their corresponding P-values are indicated.

Therefore, metabolic dysfunction is transcriptionally embedded in circulating myeloid cells. The identified independent associations of IR and GB with these myeloid cell states also reinforce that they affect the inflammatory landscape differently in type 2 diabetes.

### Distinct metabolic reprogramming underlies the molecular perturbations in the IR and the GB axes

As immune cells are highly dynamic metabolic entities, and their metabolic state is intricately linked to their phenotype and function, we next sought to identify the metabolic shifts associated with the IR and GB axes in the context of diabetes. Similar to the previous framework for path-centric identification of molecular perturbations, we developed one to compare metabolic perturbations along the IR and GB axes. Using a genome-wide metabolic network curated via Human1^27^, we constructed IR- and GB-top-ranked metabolic paths (TopMetPaths) by weighting enzymes according to their correlation estimates with the IR and GB axes. Each active and repressed TopMetPath for IR and GB captures the metabolic rewiring associated with each clinical axis. These TopMetPaths indicated distinct metabolic perturbations along the two axes while also revealing common metabolic programs that converge in their co-occurrence. These transcriptome-derived metabolic signatures were further examined in relation to their corresponding metabolomic alterations in the independent Arivale cohort (Figure 6a Workflow).

**Figure 6.**
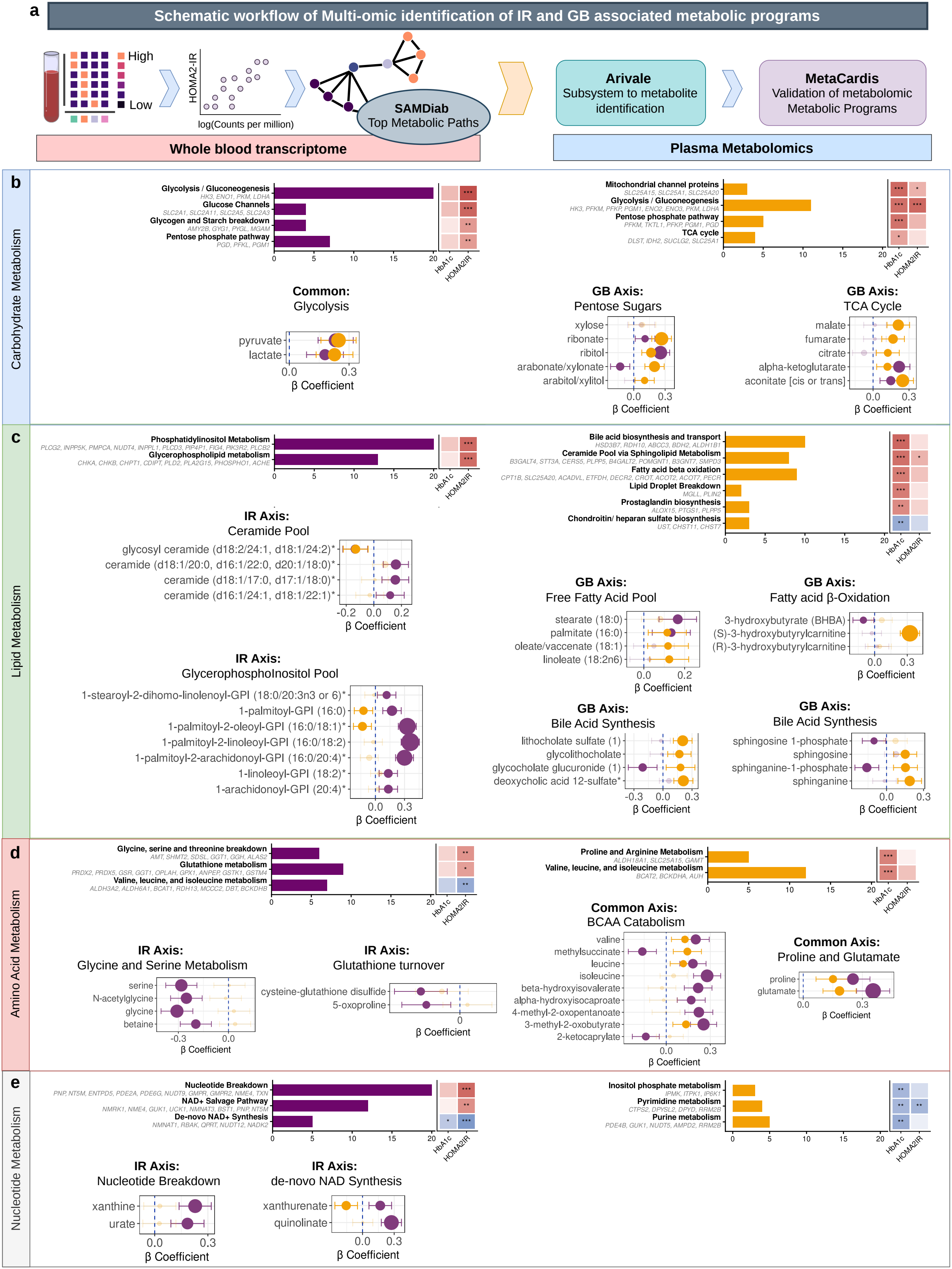
Distinct metabolic reprogramming along the insulin resistance (IR) and glycemic burden (GB) axes. **(a)** Schematic representation of the framework used to identify and compare metabolic perturbations associated with the IR and GB axes. Genome-scale metabolic network reconstruction using Human1 was integrated with transcriptomic association estimates to identify axis-specific, top-ranked active and repressed metabolic paths (TopMetPaths). The resulting metabolic signatures were compared with the corresponding serum metabolite associations in the independent Arivale cohort. **(b–e)** Axis-specific transcriptional alterations across four major metabolic categories: **(b)** carbohydrate metabolism, **(c)** lipid metabolism, **(d)** amino acid metabolism, and **(e)** nucleotide metabolism. Horizontal bars represent the number of genes associated with each metabolic pathway in the IR- and GB-associated TopMetPaths. Adjacent heatmaps show the association between pathway representation and HbA1c and HOMA2-IR, with asterisks denoting statistical significance. Purple and orange represent IR- and GB-associated metabolic programs, respectively. The right panels show associations between representative serum metabolites and the corresponding clinical axes in the Arivale cohort, expressed as regression coefficients **(β)** with confidence intervals. These include metabolites associated with **(b)** glycolysis, the tricarboxylic acid (TCA) cycle, and pentose sugar metabolism; **(c)** glycerophosphoinositol and ceramide metabolism, free fatty acid availability, fatty acid β-oxidation, and bile acid synthesis; **(d)** glutathione turnover, glycine and serine metabolism, proline and glutamate metabolism, and branched-chain amino acid (BCAA) catabolism; and **(e)** nucleotide breakdown and de novo NAD⁺ biosynthesis. Purple and orange points denote associations with HOMA2-IR and HbA1c, respectively. Icons adapted from Bioicons.

### IR and GB exhibit distinct transcriptional adaptations in glucose metabolism, both leading to an increase in glycolytic output

IR-associated metabolic shifts were characterized by alterations in glucose availability and utilization, with increased representation of glycogen metabolism, including glycogen breakdown (PYGL) and its regulatory machinery (GSK3A, GYG), and increased expression of facilitative sugar transporters (GLUT1, GLUT3, GLUT5, and GLUT11) (Figure 6b, left). In contrast, the GB axis was characterized by increased representation of core glycolytic enzymes and enzymes of the pentose phosphate pathway (Figure 6b, right). Despite these differences, both axes converged on alterations in glucose metabolism, with higher serum lactate and pyruvate in the Arivale cohort (Figure 6b, bottom).

### Lipid metabolic alterations further distinguished the IR and GB axes

The IR axis was marked by glycerophospholipid metabolism, with increased glycerophosphoinositol production and turnover (Figure 6c, left). The GB axis showed coordinated changes in lipid mobilization, mitochondrial fatty acid utilization, and lipid biosynthesis (Figure 6c, right). Increased expression of lipid droplet and mobilization genes (PLIN2, MGLL) suggested altered regulation of the free fatty acid pool, accompanied by upregulation of mitochondrial fatty acid transport (SLC25A20) and β-oxidation genes (CPT1B, ACADVL), potentially favoring fatty acids as an alternative energy substrate. Higher expression of β-oxidation and TCA cycle enzymes, and of the citrate transporter SLC25A1, further points to altered mitochondrial carbon metabolism and citrate partitioning between mitochondrial and cytoplasmic compartments. Sphingolipid metabolism and bile acid synthesis and transport were also positively associated with the GB axis.

### Alterations in amino acid metabolism and redox homeostasis were prominent along both axes but involved distinct metabolic routes

IR-associated TopMetPaths showed altered BCAA catabolism, increased proline and glutamate production, and increased glycine, serine, and threonine catabolism (Figure 6d, left). A marked increase in the gamma-glutamyl cycle, together with elevated serum intermediates, suggested enhanced glutathione turnover and a response to oxidative stress (Figure 6d). The GB axis also showed altered BCAA metabolism and proline and arginine biosynthesis via different routes (Figure 6d, right), with corresponding changes in serum metabolites.

### Nucleotide metabolism revealed divergent adaptations in NAD+ homeostasis and nucleotide turnover

IR-associated TopMetPaths shifted toward NAD+ metabolism, with increased nucleotide breakdown and salvage, potentially reflecting altered redox requirements. Genes for de novo NAD+ synthesis and NADP+ production (QPRT, NMNAT1, NADK2) were reduced (Figure 6e, left), while serum purine catabolites (urate, xanthine) and quinolinate were elevated. Quinolinate accumulation alongside reduced QPRT expression is consistent with restricted conversion of quinolinate to NAD+, indicating coordinated changes in nucleotide turnover and NAD(P)+ homeostasis along the IR axis.

### Transcriptome-derived metabolic programs are consistent with plasma metabolite abundance in the MetaCardis cohort

To support these observations, we next examined the metabolomic associations of these pathways in the independent MetaCardis cohort. The metabolites identified per pathway were used to calculate a collective pathway score for each metabolic program, and these scores were further assessed for their associations along the IR and GB axes (Figure 7a). Additionally, to test whether these pathway-derived metabolomic signatures collectively reflected the clinical variation associated with insulin resistance and hyperglycemia, we also performed a principal component analysis (PCA) on the IR- and GB-associated pathways in the MetaCardis cohort (Figure 7b). Overlaying continuous HOMA2-IR and HbA1c values showed clear clinical gradients across the PCA, while stratification by insulin resistance and glycemic status further demonstrated corresponding class segregation. Together, these findings demonstrate that the pathway-derived metabolomic signatures capture the clinical architecture of insulin resistance and hyperglycemia across independent cohorts.

**Figure 7:**
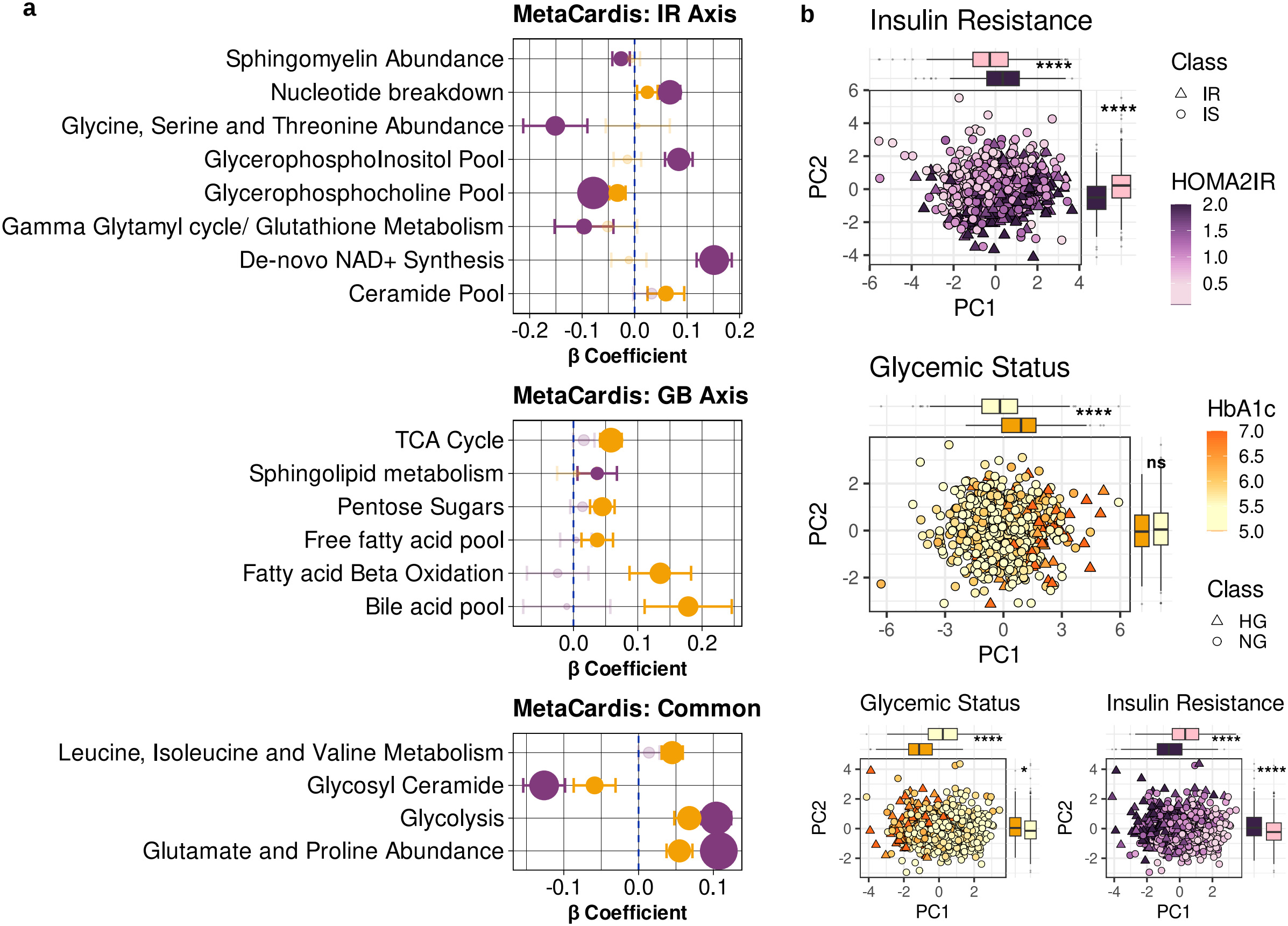
Independent validation of transcriptome-derived metabolic programs using plasma metabolite profiles in the MetaCardis cohort. **(a)** Validation of metabolic programs associated with insulin resistance (IR) and glycemic burden (GB) using pathway-derived metabolite scores in the MetaCardis cohort. Forest plots show the regression coefficients **(β)** and their corresponding confidence intervals for the associations between individual metabolic program scores and the respective clinical axes. Metabolic programs are grouped into IR-associated (purple), GB-associated (orange), and common (purple and orange) programs. The dashed vertical line indicates β = 0. **(b)** Principal component analysis (PCA) of metabolomic signatures derived from the IR- and GB-associated metabolic programs in the MetaCardis cohort. The upper panels show the distribution of samples across PC1 and PC2, with continuous HOMA2-IR and HbA1c values represented by color gradients and insulin resistance (IR/IS) and glycemic status (HG/NG) indicated by point shapes. The corresponding marginal boxplots illustrate the distribution of PCA scores across clinical groups. The lower panels show the same PCA space stratified by glycemic status and insulin resistance, respectively. Statistical significance of differences between groups is indicated above the boxplots (ns, not significant; *P < 0.05; ****P < 0.0001).

### IR- and GB-associated metabolic programs show heterogeneous responses to lifestyle intervention

Next, we sought to check whether lifestyle intervention modifies insulin resistance and glycemic burden to the same extent, and, if so, whether the molecular signatures identified for each axis respond accordingly. For this, we used a linear mixed-model approach in the longitudinal Arivale cohort (Figure 8a, workflow). Clinically, HbA1c, HOMAIR, and BMI shift at different rates. HbA1c and BMI showed a more pronounced reduction with lifestyle intervention than with HOMAIR, which was more resistant to change (Figure 8b). While clinical parameters showed a significant association with the lifestyle intervention, the metabolic programs associated with either axis responded differently to the intervention.

**Figure 8.**
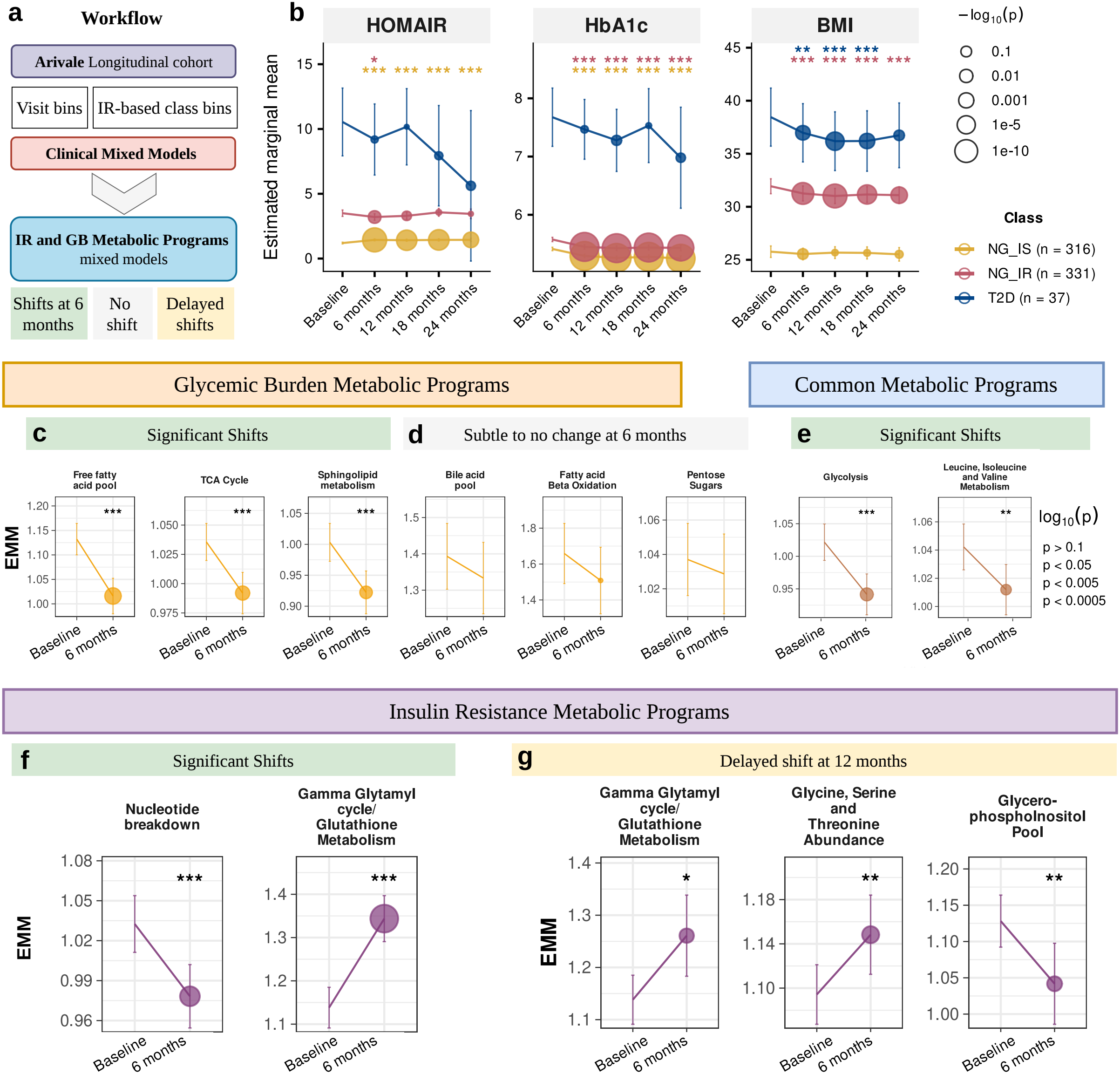
Lifestyle intervention differentially modifies clinical parameters and molecular programs associated with the insulin resistance and glycemic burden axes in the longitudinal Arivale cohort. **(a)** Schematic workflow of the analysis. **(b)** Estimated marginal means (EMM) from linear mixed models for HOMA-IR, HbA1c, and BMI at baseline and at 6, 12, 18, and 24 months of lifestyle intervention. Participants are grouped by class: normoglycemic insulin-sensitive (NG_IS, n = 316; yellow), normoglycemic insulin-resistant (NG_IR, n = 331; red) and type 2 diabetes (T2D, n = 37; blue). Point size is proportional to −log_10_(p) for the change from baseline, and asterisks, coloured by class, give the significance of that change at each time point (*p < 0.05, **p < 0.005, ***p < 0.0005). (c and d) Metabolic programs on the glycemic burden (GB) axis and **(e)** programs common to both axes. EMM of the program abundance score at baseline and at 6 months is shown. Programs with significant shifts at 6 months are in **(c)** and **(e)**. GB programs with subtle to no change at 6 months are in **(d)**. (f and g) Metabolic programs on the insulin resistance (IR) axis, grouped by response: significant shift at 6 months **(f)**, and delayed shift observed only at 12 months **(g)**. In (b–g), marker size is proportional to −log10(p) of the change from baseline (see size legends: p > 0.1, < 0.05, < 0.005, < 0.0005). Asterisks denote significance as in **(a)**. Programs with no significant change show no marker.

GB metabolic programs, including the free fatty acid pool, sphingolipid metabolism, and TCA cycle, showed a trend similar to HbA1c (Figure 8c). Whereas pathways such as Bile acid synthesis, fatty acid beta-oxidation, and pentose metabolism were much more resistant to change (Figure 8d). Similarly, molecular programs associated with both IR and GB axes showed a heterogeneous response to lifestyle interventions, with the end products of glycolysis and branched-chain amino acid catabolism decreasing significantly (Figure 8e) over 6 months, while no significant shift was noted in the abundance of the ceramide pool and proline and glutamate abundance (Supplementary Figure S2a).

Despite the subdued response to the decrease in HOMAIR, IR metabolic programs still showed heterogeneous responses to lifestyle interventions. Programs such as nucleotide breakdown and glutathione metabolism/gamma-glutamyl cycle were modifiable with lifestyle intervention over 6 months (Figure 8f). In contrast, others, such as nicotinate and nicotinamide breakdown and glycerophosphocholine metabolism, were resistant to significant shifts (Supplementary Figure S2b). Glycine, serine, and threonine abundance and glycerophosphoinositol biosynthesis, on the other hand, showed a delayed response only at 12 months (Figure 8g). Our results suggest that studying their modifiability across different interventional approaches could further inform the design of a treatment regimen targeting the more resistant molecular phenotypes.

## Discussion

Type 2 diabetes is increasingly identified as a heterogeneous disorder in which individuals with similar glycemic status can exhibit substantially different underlying metabolic and immune phenotypes. Across the several pillars of metabolic disorders, insulin resistance and glycemic burden are often the ones that stand out in their excess in the context of diabetes and its many complications. Importantly, managing one does not necessarily imply a corresponding improvement in the other. Therefore, understanding their individual contributions at the clinical, immune, and metabolic level becomes imperative. In this study, we treated insulin resistance (IR) and glycemic burden (GB) as continuous, mutually adjusted axes rather than categorical labels. Using HOMA2-IR and HbA1c in the deeply phenotyped South Asian SAMDiab cohort, we found that each axis carries its own clinical, immune, and metabolic signature. Our analyses identified reproducible molecular programs associated with metabolic dysfunction and revealed differences in their cellular organization, metabolic consequences, and responsiveness to lifestyle intervention. Together, our findings support the need for a multidimensional view of diabetes, as conventional measures of glycemic control do not fully capture the biological heterogeneity underlying disease progression and complications.

Coherent patterns emerged across clinical associations, transcriptome-integrated networks, metabolic programs, and signaling pathways. Clinical features associated with IR (neutrophil abundance, CRP, serum urate, and cystatin C) differed from those associated with GB (eosinophils, platelets, ketone bodies, and apolipoprotein measures), even after mutual adjustment. Several associations were reproduced in the independent Arivale and MetaCardis cohorts, particularly the relationship between neutrophil abundance and IR. Consistent with these observations, the IR-associated TopNet was enriched in cellular stress and adaptation pathways, including p38/MAPK, WNT and ERK signaling, oxidative stress, mitophagy, autophagy, glycogen breakdown, and neutrophil degranulation. Conversely, reduced representation of ribosome biogenesis, DNA repair, and cellular maintenance pathways suggested broader alterations in cellular homeostasis.

The immune-cell analysis further linked the IR-associated molecular phenotype to the circulating myeloid compartment. IR-associated network genes showed their strongest associations with the abundance of neutrophils and immature granulocytes. Specific granule genes were associated with both populations, whereas primary granule genes were preferentially associated with immature granulocytes. Together with the association of the CD66b/CD16 ratio with HOMA2-IR, these findings suggest altered granulopoiesis and neutrophil maturation, alongside increased effector activity. Concordant plasma protein associations in Arivale further supported this phenotype. Given the roles of neutrophils in oxidative stress, vascular inflammation, and tissue injury, these findings implicate neutrophil-associated programs as potential links between insulin resistance and downstream complications. However, their causal contribution remains to be established.

In contrast, the GB-associated network was enriched for leukocyte migration, integrin-mediated adhesion, chemokine signaling, lymphocyte activation, and intercellular communication, and was associated with eosinophil abundance. Although both networks included MAPK and apoptosis-related processes, they involved largely distinct molecular components, suggesting convergence at the pathway level without necessarily reflecting equivalent cellular responses.

Metabolic network analysis further revealed distinct adaptations along the two axes. IR was associated with altered glucose transport and glycogen metabolism, BCAA catabolism, glutathione turnover, NAD metabolism, and glycerophospholipid metabolism, pointing towards changes in substrate handling and redox homeostasis. Conversely, GB-associated programs involved lipid mobilization, mitochondrial fatty acid oxidation, TCA-cycle metabolism, and the pentose phosphate pathway. Although glycolysis and BCAA metabolism were altered along both axes, their underlying transcriptional programs differed.

Finally, the corresponding metabolomic signatures were corroborated in Arivale, which was then used to identify the most perturbed metabolic programs and independently recapitulated in MetaCardis. Their ability to capture continuous HOMA2-IR and HbA1c gradients suggests that these pathway-derived signatures reflect distinct dimensions of metabolic dysfunction beyond categorical disease classification.

These findings are consistent with the view that insulin resistance has systemic consequences that extend beyond glucose homeostasis and may contribute to inflammatory and vascular phenotypes before or independently of overt hyperglycemia.

Further, the longitudinal analysis suggests that molecular recovery does not necessarily parallel improvement in conventional clinical measures. BMI and HbA1c showed stronger responses to lifestyle intervention than HOMA-IR, whereas metabolic programs related to glycemic burden generally tracked HbA1c. The programs showed heterogeneous responses, with some responding to the intervention while others remained relatively stable or changed only after a prolonged period. Delayed changes in glycine, serine, and threonine metabolism further demonstrate that molecular responses may occur on different timescales from clinical improvement. These findings suggest that a reduction in glycemic burden or adiposity may not fully resolve the metabolic programs established during insulin resistance.

Lastly, several limitations should be considered while interpreting the results. First, despite a well-distributed population in SAMDiab, the sample size is small. This is, however, effectively compensated by testing the observations across other large-scale cohorts. Second, blood is enriched with neutrophils; the whole-blood transcriptome would largely show perturbations in neutrophils, which account for 60% of the white blood cell population. Signals from lymphocytes, monocytes, and other immune cells, while present, can largely be subdued in this case. It cannot be determined whether they too show a distinct IR phenotype. But given that many mediators of chronic inflammation are strongly associated with neutrophils, alterations in neutrophil state are important in the context of diabetes. Third, HOMA-IR is a surrogate rather than a direct measure of insulin sensitivity. Keeping this in mind, we included individuals who have recently been diagnosed with diabetes, rather than have had it for a long time.

Overall, this study provides a multi-layered framework for resolving metabolic heterogeneity beyond conventional glycemic classification. The integration of clinical, transcriptomic, immune, and metabolomic measurements identifies coherent cellular and metabolic programs associated with insulin resistance and glycemic burden. It demonstrates that these programs differ in their clinical correlates and modifiability. In particular, the association of insulin resistance with granulopoietic and neutrophil effector programs highlights an immune component of metabolic dysfunction that warrants further investigation. More broadly, resolving the molecular programs underlying individual metabolic phenotypes may help identify persistent biological states that are not apparent from routine clinical measurements and could ultimately inform more targeted intervention strategies.

## Methods

### Cohort Development

#### SAMDiab

We recruited 54 treatment-naive individuals of South Asian ethnicity (30 women, 24 men; age 16–78 years; BMI 16.5–55 kg/m²) spanning the normoglycemic, prediabetic, and diabetic spectrum (HbA1c 4.5–14.5%) at Jnana Sanjeevini Diabetes Hospital, Bengaluru. Participants with diabetes were recently diagnosed to limit the confounding effect of long-standing pancreatic β-cell exhaustion on insulin resistance estimates. Exclusion criteria included no prior use of glucose-lowering medications and no signs of infection. Venous blood was collected after a 12-hour overnight fast. A single draw provided all clinical laboratory tests, the complete blood count (CBC), and whole-blood RNA for transcriptomics. Anthropometric measurements were taken at the same visit.

#### Arivale

Arivale was a community-based scientific wellness program that collected clinical laboratory tests, CBC, plasma proteomics, plasma metabolomics, and anthropometrics, and delivered personalized lifestyle coaching to participants over time^20^. We used baseline data from 764 individuals spanning the metabolic syndrome spectrum for cross-sectional validation. For the longitudinal analysis, we used 684 participants with follow-up at 6, 12, 18, and 24 months of lifestyle intervention. These comprised normoglycemic insulin-sensitive (NG_IS, n = 316), normoglycemic insulin-resistant (NG_IR, n = 331), and type 2 diabetes (T2D, n = 37) groups. Data were de-identified, and participants had consented to their use in research.

#### MetaCardis

MetaCardis is a European, diabetes-centered cardiometabolic cohort with deep clinical phenotyping, CBC, and plasma metabolomics^19,28^. We analyzed 1,052 individuals, with required clinical and metabolomic data independently collated from the two studies to obtain a complete clinical profile for downstream validation of the outcomes. Baseline HbA1c, plasma metabolomics, and anthropometric measures were obtained from Fromentin et al. (2022), while HOMAIR and remaining clinical parameters were collected and matched from Molinaro, A., Bel Lassen, P., Henricsson, M., et al. (2020).

### Clinical phenotyping and definition of the IR and GB axes

#### Clinical and laboratory measurements

In SAMDiab, approximately 50 clinical laboratory tests were performed on fasting samples at the clinic. They covered glycemic indices (fasting glucose, insulin, HbA1c), lipid profile (total cholesterol, LDL, HDL, triglycerides, apolipoproteins A1 and B), liver function (SGOT, SGPT), renal and urate markers (cystatin C, uric acid), ketone bodies, amylase, serum copper, and C-reactive protein (CRP). A CBC with 6 Part Differential was obtained on SYSMEX XN-1000, yielding absolute counts of neutrophils (NAC), lymphocytes (LAC), monocytes (MAC), eosinophils (EAC), basophils (BAC), and, additionally, immature granulocytes (ImGran). Height, weight, and BMI were recorded at the visit. The corresponding variables in Arivale and MetaCardis were taken from the de-identified cohort data releases and source data, respectively.

Quantifying the two axes. We treated glycemic burden (GB) and insulin resistance (IR) as continuous axes. GB was quantified by HbA1c, which reflects long-term glycemia. IR was quantified using HOMA2-IR, computed from fasting glucose and fasting insulin with the HOMA2 model^29,30^. HOMA2-B was calculated in the same way as a measure of β-cell function in SAMDiab. HOMA2-IR and HbA1c were log_10_-transformed where indicated in the figures. The same definitions were applied in Arivale (HOMA-IR) and MetaCardis (exp(HOMA2-IR)). Because the two axes are correlated, every downstream analysis either adjusts for the second axis or tests them side by side.

#### Categorical states

For classification analyses only, individuals were assigned to insulin-resistant (IR) or insulin-sensitive (IS) states by a HOMA2-IR threshold of 1.8 and 1.4 in the case of HOMA-IR, and to hyperglycemic (HG) or normoglycemic (NG) states by an HbA1c threshold of 6.4. Individuals with type 2 diabetes in Arivale were defined as having an HbA1c greater than 6.4. These categories were used only for classifier labels (in Random Forest signatures), for group comparisons of protein abundance (IS vs IR), and for the NG_IS, NG_IR, and T2D groups in the longitudinal analysis.

### Sample collection, Whole-blood RNA sequencing, and transcriptome processing

Whole blood from the fasting draw was collected into an RNA-stabilizing solution, RNAlater, and stored at -80°C, while preserving cellular integrity until further processing. Total RNA was extracted from the cellular pellet with the RiboPure™ RNA Purification Kit, ensuring reduced representation of cell-free mRNA, and assessed for concentration and integrity. Libraries were prepared, and samples were sequenced on Illumina HiSeq and NovaSeq platforms. Counts were normalized with edgeR^31^ to get log-transformed counts per million (logCPM). For all gene association and pathway score analyses, we used logCPM values for each gene.

### Clinical association analyses and cross-cohort validation

#### Clinical correlation network

To identify clinical, cellular, and biochemical parameters that vary progressively with each axis, we computed pairwise Pearson correlations between every parameter and HOMA2-IR or HbA1c in SAMDiab. P-values were adjusted for multiple testing by the Benjamini–Hochberg procedure, and associations at FDR < 0.1 were retained. Significant parameter–axis pairs were assembled into an association network in which the two axes and the associated parameters are nodes, and edges denote significant correlations (visualized with Cytoscape^32^). Parameters connected to only one axis were classed as IR-specific or GB-specific, and those connected to both as shared.

#### Axis-independent associations

To separate features associated with insulin resistance from those associated with glycemia, we fitted a multiple linear regression model for each parameter of the form *Parameter* ∼ *HOMA2IR + HbA1c*. The coefficient for each axis (β) therefore reflects its association with the parameter while holding the other axis constant. Model results for immune and metabolic markers are shown as radar plots of -*log*10(*P*) (Figure 1d).

#### Validation in Arivale and MetaCardis

The SAMDiab findings were tested independently in each validation cohort. For immune parameters (NAC, LAC, MAC, EAC, BAC, and platelets) and CRP, we fitted the same regression model against HOMA2-IR/HOMA-IR and HbA1c within each cohort and report β with 95% confidence intervals and P values (Figure 1e,f). Validation was assessed by concordant direction and significance of β for the axis in which a parameter was identified in SAMDiab. Cohorts were never pooled for any analysis, given the different measures of insulin resistance.

### Gene–axis correlation, network mining (TopNets) and functional enrichment

#### Gene-level association with each axis

For every expressed gene, we computed the Pearson correlation between normalized expression and *log*_10_ (HOMA2-IR) and, separately, *log*_10_(HbA1c) across the 54 SAMDiab samples. Genes with *p value* < 0.05 were considered associated with an axis. Overlap between the IR-associated and GB-associated gene sets was visualized as Venn diagrams, separately for positive and negative correlations (Figure 2b,c).

#### Network-based identification of the most perturbed subnetworks

To move from single genes to interacting modules, we adapted a path-based network-mining framework. The gene-wise Pearson correlation estimates for each axis were mapped as node weights onto the Decagon protein–protein interaction network^24^, a curated knowledge-based network. The edge weight *EW_ij_* for an edge in a given context-specific network, comprising nodes *N_i_* and *N_j_* was calculated as:

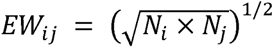

For each axis, we then extracted the top-ranked paths, consisting of the first 500 nodes, based on Dijkstra’s algorithm, with the highest cumulative perturbation, and referred to them as the IR and GB Active and Repressed TopNets. Each axis was analyzed independently, allowing a gene to be considered in both TopNets.

#### Functional enrichment

Genes in each TopNet were tested for over-representation in clusterProfiler^33^ against Gene Ontology Biological Process (GOBP), Reactome, WikiPathways, and KEGG. P values were corrected by the Benjamini–Hochberg method, and terms with q < 0.05 were retained. Related and redundant terms were merged to get the meaningful pathways, which were further grouped into signaling, stress-response, immune-effector, cell-adhesion, and metabolic programs, and the direction and strength of each pathway’s association with HOMA2-IR and HbA1c were summarized from the gene-level correlation estimates calculated by an average of logCPM values of all enriched genes (Figure 2d–g).

### Random forest pathway signatures and axis specificity

#### Feature sets

Classifiers used per-sample pathway scores of enriched TopNet pathways as features, computed as the mean of logCPM values. The IR feature set comprised the previously identified signaling, stress, and immune-effector pathways. The GB feature set comprised cell–cell interaction and signaling pathways. The signatures are therefore pathway-level, not gene-level.

#### Class definitions

Each feature set was used to classify individuals into binary classes based on clinical cutoffs applied to the 54 SAMDiab samples in Table 1.

**Table 1:** SAMDiab clinical class segregation.

| **S. No.** | **Clinical Parameter** | **Reference class** | **Adverse class** | **Cutoff** |
|---|---|---|---|---|
| 1 | HOMA2-IR | Insulin sensitive (IS) | Insulin resistant (IR) | < 1.4 vs ≥ 1.4 |
| 2 | HbA1c | Normoglycemic (NG) | Hyperglycemic (HG) | < 6.4% vs ≥ 6.4% |
| 3 | HOMA2-B | Normal β-cell function | Low β-cell function | ≥ 70 vs < 70 |
| 4 | BMI | Normal | High | < 25 vs ≥ 25 kg/m<sup>2</sup> |
| 5 | LDL | Normal | High | ≤ 100 vs > 100 mg/dL |
| 6 | HDL | Normal | Low | ≥ 40 vs < 40 mg/dL |
| 7 | Triglycerides | Normal | High | < 150 vs ≥ 150 mg/dL |

**Table 2:**
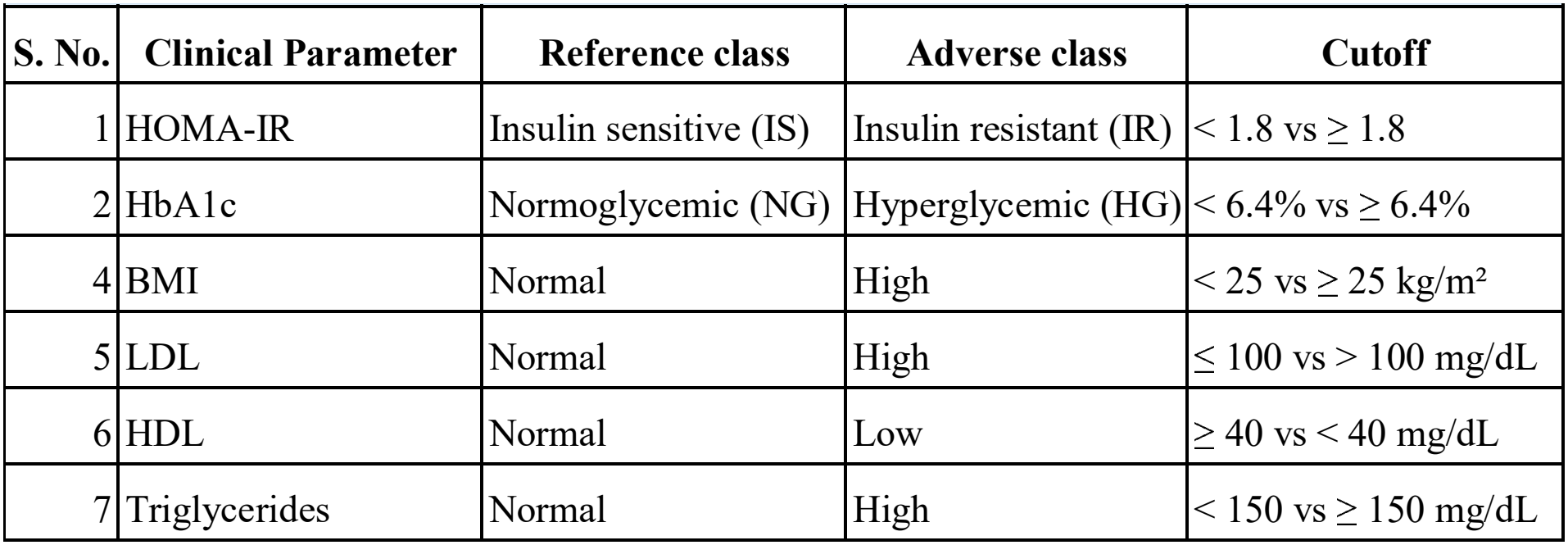
Arivale clinical class segregation.

| **S. No.** | **Clinical Parameter** | **Reference class** | **Adverse class** | **Cutoff** |
|---|---|---|---|---|
| 1 | HOMA-IR | Insulin sensitive (IS) | Insulin resistant (IR) | < 1.8 vs ≥ 1.8 |
| 2 | HbA1c | Normoglycemic (NG) | Hyperglycemic (HG) | < 6.4% vs ≥ 6.4% |
| 4 | BMI | Normal | High | < 25 vs ≥ 25 kg/m<sup>2</sup> |
| 5 | LDL | Normal | High | ≤ 100 vs > 100 mg/dL |
| 6 | HDL | Normal | Low | ≥ 40 vs < 40 mg/dL |
| 7 | Triglycerides | Normal | High | < 150 vs ≥ 150 mg/dL |

**Table 3:** MetaCardis clinical class segregation.

| **S. No.** | **Clinical Parameter** | **Reference class** | **Adverse class** | **Cutoff** |
|---|---|---|---|---|
| 1 | HOMA2-IR | Insulin sensitive (IS) | Insulin resistant (IR) | < 1.4 vs ≥ 1.4 |
| 2 | HbA1c | Normoglycemic (NG) | Hyperglycemic (HG) | < 6.4% vs ≥ 6.4% |
| 4 | BMI | Normal | High | < 25 vs ≥ 25 kg/m<sup>2</sup> |
| 7 | Triglycerides | Normal | High | < 150 vs ≥ 150 mg/dL |

#### Training and evaluation

For each target-feature set, the full procedure was repeated 100 times using random seeds 1–100. In each repetition, individuals were split by stratified random sampling into a 60% training set and a 40% held-out test set. A random forest model was fitted to the training set, with 5-fold cross-validation repeated 3 times to maximize the area under the ROC curve (AUC-ROC). Predicted class probabilities for the held-out samples were used to compute AUC-ROC, area under the precision–recall curve (AUC-PR), sensitivity, and specificity. ROC curves (pROC) from each repetition were interpolated onto a common grid of 101 false-positive-rate values. We report the median ROC curve with its 2.5th–97.5th percentile band, and the distribution of AUC-ROC across the 100 repetitions (Figure 3a). Summary AUC values are medians in Figures 3b and 3c.

#### Axis specificity

To test whether each signature captured its own axis rather than a generalized metabolic dysfunction, the same pipeline was applied to all seven targets in Table 1 above using the same pathway features. ROCs were compared across all clinical classifications, and the programs were considered specific if their classification performance was highest for their own axis (HOMA2-IR for the IR signature; HbA1c for the GB signature).

#### Univariable association of individual pathways

For each pathway and each target, we fitted a single-feature logistic regression (binomial GLM) on all 54 samples and computed McFadden’s pseudo-R². The ten highest-ranked pathways per axis are shown in Supplementary Fig. S1.

### Integration with immune-cell composition and plasma proteomics

#### Gene–immune cell correlations

To link network-derived programs to their likely cellular origin, we computed Pearson correlations between the expression of every TopNet gene and the absolute counts of six circulating populations from the CBC: basophils (BAC), eosinophils (EAC), lymphocytes (LAC), monocytes (MAC), neutrophils (NAC), and immature granulocytes (ImGran). Differences in the distribution of correlation estimates across cell types were tested using the Kruskal–Wallis test (Figure 4a). Significant genes from IR TopNet for each cell pair were assembled into an association network for each axis, with node color indicating the gene’s correlation with that axis (Figures 4b, 5a).

As an indicator of the immature-to-mature granulocyte balance, we computed for each sample the CEACAM8/FCGR3A (CD66b/CD16) ratio as the difference between the log-CPM values of CEACAM8 and FCGR3A, which is the log ratio of their expression, and correlated it by Pearson correlation with ImGran, NAC, and log_10_ HOMA2-IR (Figure 4f).

Eosinophil signature. Eosinophil marker genes were obtained from the Human Protein Atlas blood-cell transcriptome^25,26^ with a blood-specificity score. Their mean normalized expression was correlated with EAC and with *log*_10_(*HbA1c*) (Figure 5b).

#### Plasma proteomic validation in cross-sectional Arivale cohort

To test whether the transcriptional neutrophil programs are reflected in circulating proteins, we used baseline plasma proteomics from the 764 Arivale participants. Only proteins from the inflammation (INF) and cardiovascular (CVD) panels were considered. Proteins were matched by gene name to the specific-granule, primary-granule, and neutrophil-degranulation gene sets defined above. The matched proteins were CEACAM8 and RETN for specific granules; MPO and AZU1 for primary granules; and PLAU, CTSZ, RETN, AZU1, ANPEP, MMP9, CTSD, MPO, ITGB2, CEACAM8, and PGLYRP1 for neutrophil degranulation. For each individual, a composite score was calculated as the mean scaled abundance of the matched proteins. The composite scores were correlated with the neutrophil absolute count (NAC) using Pearson correlation, with a linear fit (Figure 4h, left). Individuals were classified as insulin sensitive (IS) or insulin resistant (IR) by HOMA-IR < 1.8 versus ≥ 1.8, and composite scores were compared between IS and IR groups by a two-sided Welch’s t-test (Figure 4h, right).

### Metabolic network analysis (TopMetPaths) and metabolomic validation

#### Metabolic paths

To compare metabolic perturbations along the two axes, we applied a path-centric framework to the genome-scale human metabolic reconstruction Human1^27^. Reactions were assigned gene-level Pearson estimates as weights, derived from the enzymes that catalyze them, using the gene–protein–reaction rule. We then extracted, for each axis, the highest-ranking, i.e., 98^th^ percentile, active (positively weighted) and repressed (negatively weighted) metabolic paths, which we refer to as TopMetPaths.

#### Mapping to metabolic programs

Genes were assigned to metabolic programs through the subsystem annotation of Human1 reactions. For each subsystem, we compiled a gene-set table (term-to-gene format) listing the genes (as symbols) involved in its reactions, and a subsystem–metabolite–gene linkage table listing every metabolite (with compartment) that participates in the subsystem’s reactions, along with the genes of those reactions. The number of TopMetPath genes per program and its association with each axis are shown in Figure 6b–e.

#### Serum metabolomics in Arivale (metabolites for each program)

Arivale serum metabolomics was used to identify metabolites that reflect the pathways found in SAMDiab. We used data from the 764 Arivale participants (1,296 metabolites; metabolite identifiers and sub-pathways from the platform metadata. Each metabolite was standardized (z-scored) across individuals. For every metabolite, we fitted a linear model: *metabolite ∼ scale(HOMA-IR) + scale(HbA1c)*, so that each coefficient is the change in metabolite SD per SD of one axis, adjusted for the other. We report β, 95% confidence intervals from the model (confint), and P values. In the forest plots (Figure 6), points with P < 0.05 are drawn in opaque colors and others in faded colors, and marker size is proportional to -*log*10(*P*). Representative metabolites for each program were selected from the program’s by-products, marker metabolites, and upstream substrates. These metabolite sets define the metabolic programs that were then tested in MetaCardis.

#### Pathway scores and validation in MetaCardis

MetaCardis served as the independent cohort for validating the Arivale-derived metabolic programs. We used its serum metabolomics data, as normalized in the source publication, and merged it with clinical data for individuals present in both. HOMA2-IR in the MetaCardis data is natural-log transformed and was back-transformed to define IR (≥ 1.4) versus IS (< 1.4). HG and NG were defined as HbA1c ≥ 6.4% and < 6.4%, respectively. Programs were defined as sets of metabolites linked to pathways in the IR-associated, GB-associated, and common (both axes) pathway– metabolite tables (built from the TopMetPath programs and the Arivale metabolite associations) restricted to metabolites measured in MetaCardis. For each individual and pathway, the pathway score was the mean of the normalized abundance of the pathway’s metabolites. Each score was regressed on standardized HOMA2-IR and standardized HbA1c in a joint linear model, with the requirement of at least 10 complete observations. Forest plots show β with 95% intervals (β ± 1.96 SE), and marker size is proportional to -*log*10(*P*) (Figure 7a).

To test whether the programs jointly track the clinical gradients, we performed principal component analyses separately on the IR, GB, and common-pathway score matrices, excluding individuals with missing scores. Samples were colored by continuous HbA1c (GB programs) or HOMA2-IR (IR programs) and shaped by class, with marginal box plots of PC1 and PC2 by class. Differences between classes were tested using the two-sided Wilcoxon rank-sum test and are indicated by asterisks (Figure 7b).

### Longitudinal analysis of lifestyle intervention

#### Longitudinal data and visit definition

We analyzed Arivale participants who had at least two clinical blood draws during the lifestyle coaching program (n = 684 in the baseline class). Each draw was assigned to a visit based on the number of days since the first draw: baseline (≤ 90 days), 6 months (91–274 days), 12 months (275–456 days), 18 months (457– 639 days), and 24 months (640–820 days). BMI was taken from the most recent weight record for the same participant within 90 days of the draw; otherwise, it was missing. Participants were classified at baseline as NG_IS (HbA1c < 6.4% and HOMA-IR < 1.8), NG_IR (HbA1c < 6.4% and HOMA-IR ≥ 1.8), or T2D (HbA1c ≥ 6.4%, irrespective of HOMA-IR), and this classification was carried forward to all subsequent visits.

#### Linear mixed models

HOMA-IR, HbA1c, and BMI were used as parameters for linear mixed-effects models with a random intercept for each participant, fitted with lme4 and lmerTest. Fixed effects were visits, which were categorical as described earlier. Estimated marginal means with 95% confidence intervals were obtained for each visit (and class), and each later visit was contrasted with baseline. In Fig. 8, marker size is proportional to -*log*10(*P*).

#### Metabolic programs

Longitudinal serum metabolomics were matched to the clinical visits by participant and day. For each sample, program scores were computed using the same pathway–metabolite tables as in the cross-sectional analyses, based on the mean abundance of the program’s metabolites. The scores of all 15 programs (GB, IR, and common) were modeled as above, with visit as a categorical fixed effect and a participant random intercept, in all participants together. Figures 8b–g show estimated marginal means at baseline and at 6 months, and at baseline and at 12 months, for programs inspected for a delayed response.

Programs were classified by response profile from the baseline contrasts: *significant shift* (change at 6 months), *subtle or no change* (no significant change at 6 months), and *delayed shift* (significant at 12 months but not at 6 months).

### Statistical analysis, software, and data and code availability

#### Statistics

All tests were two-sided. Correlations were Pearson unless stated. Multiple testing was controlled by the Benjamini–Hochberg false discovery rate at the thresholds given in each section (FDR < 0.1 for the clinical association network, FDR < 0.05 for gene–immune cell and enrichment analyses); unadjusted P < 0.05 was used only for the initial gene-level screen, which feeds into network mining rather than being interpreted on its own. SAMDiab was a discovery cohort without a formal power calculation, and the analyses are exploratory. Findings were therefore judged by replication in independent cohorts. No data were excluded other than as stated.

## Software

Analyses were performed in R and Python using edgeR, lme4, emmeans, CobraPy, scikit-learn, caret, igraph, and clusterProfiler. Figures were produced with ggplot2, Pheatmap, and Cytoscape.

## Data availability

Source data for all figures are provided with the paper. Whole-blood transcriptome, de-identified SAMDiab clinical and processed transcriptome data would be made available upon reasonable request to the authors. Arivale de-identified data are available through the Arivale team with a formal request. MetaCardis data are available through source data provided in the cited studies.

## Author Contributions

**DS:** Conceptualization, Funding Acquisition, Data Curation, Cohort Development, Formal Analysis, Methodology, Investigation, Validation, Writing – Original Draft.

**MV:** Cohort Development, Resources, Writing – Review & Editing.

**HG:** Investigation, Resources, Validation, Writing – Review & Editing.

**AS:** Investigation, Resources, Validation, Writing – Review & Editing.

**SS:** Cohort Development, Project Administration, Writing – Review & Editing.

**NC:** Conceptualization, Funding Acquisition, Project Administration, Cohort Development, Investigation, Supervision, Writing – Original Draft.

## Declaration of Use of Generative AI

During the preparation of this work, the authors used Claude by Anthropic to assist with the final version of language editing. The authors have reviewed and verified the accuracy of the content as needed and take full responsibility for the publication’s content.

## Ethics Statement

The study was approved by the institutional ethics governing body under project code 17/5.8.2021 and was conducted in accordance with the Declaration of Helsinki. All participants gave informed consent.

## Acknowledgements

This study was financially supported by an institutional grant: IISc’s Digital Health Initiative and national grants: Indian Council of Medical Research Extramural Ad-Hoc grant: Project ID 2021-13017 and the Department of Biotechnology (DBT) - Project ID SP/DBTO-20-0025.

The authors thank all volunteers who participated in the study. We acknowledge the clinical team at Jnana Sanjeevini Diabetes Hospital, Bengaluru, for their assistance with participant coordination, sample collection, handling, and processing. We gratefully acknowledge the MetaCardis consortium and the Arivale research initiative for making their datasets available for research, enabling the cross-cohort analyses presented in this study.

---

**Supplementary Figure 1:**
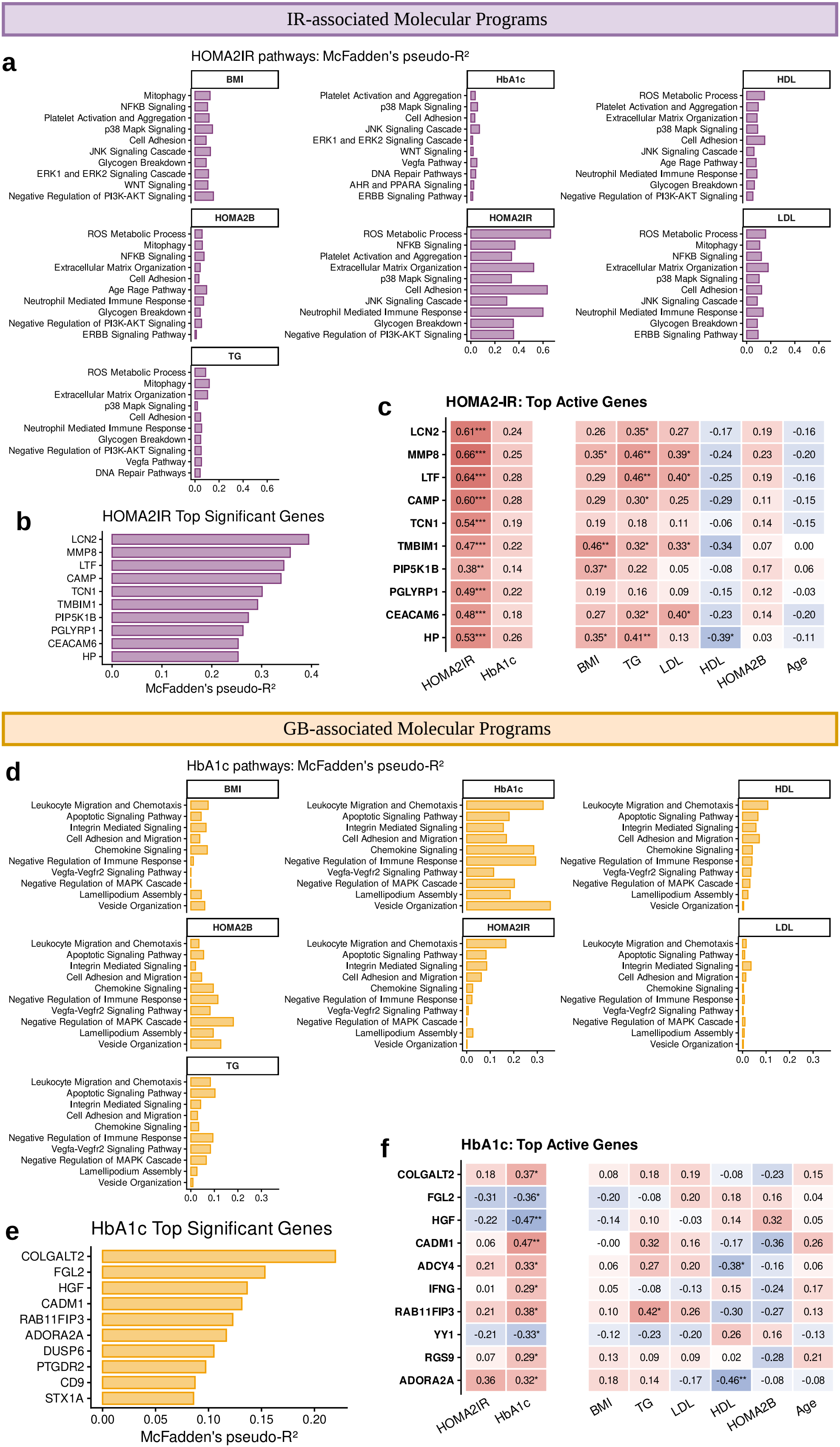
Molecular programs and gene-level analysis for insulin resistance (IR) and glycemic burden (GB). (a–c) IR-associated molecular programs. **(a)** Molecular programs (pathways) associated with HOMA2-IR. Each panel shows the ten top-ranked pathways for one clinical variable (BMI, HbA1c, HDL, HOMA2B, HOMA2IR, LDL and TG). Bars show McFadden’s pseudo-R², the variance in the clinical variable explained by each pathway. **(b)** Gene-level analysis of the HOMA2-IR-associated programs. The ten most significant genes identified from these programs, ranked by McFadden’s pseudo-R²: LCN2, MMP8, LTF, PIP5K1B, CEACAM6, HP, CEACAM8, FERMT3, OLFM4, and PRKCD. **(c)** Heatmap of Pearson correlation coefficients between the top genes and clinical variables (columns: HOMA2IR, HbA1c, BMI, TG, LDL, HDL, HOMA2B and Age). Color shows the direction and strength of the correlation (red, positive; blue, negative; scale −1.0 to 1.0). Numbers in the cells are the correlation coefficients. Asterisks mark significance (*P < 0.05, **P < 0.01, ***P < 0.001). **(d–f) GB-associated molecular programs. (d)** Molecular programs (pathways) associated with HbA1c. **(e)** Gene-level analysis of the HbA1c-associated programs. The ten most significant genes identified from these programs, ranked by McFadden’s pseudo-R²: COLGALT2, FGL2, HGF, CADM1, RAB11FIP3, ADORA2A, DUSP6, PTGDR2, CD9 and STX1A. **(f)** Heatmap of Pearson correlation coefficients between the top genes and the same clinical variables as in panel c. Color scale and significance thresholds are the same as in panel c.

**Supplementary Figure 2:**
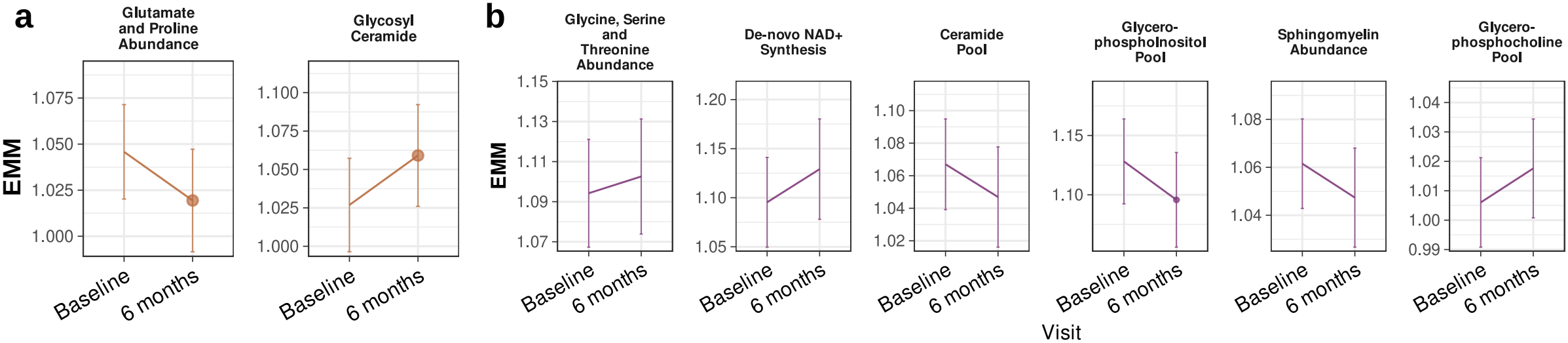
Metabolic programs with no significant shifts due to lifestyle intervention.

